# Light during sleep, nocturnal heart rate, and glucose across the type 2 diabetes spectrum: within-person and negative-control analyses of AI-READI

**DOI:** 10.64898/2026.12.22.26371301

**Authors:** William Park, Caleb Moon, Steven A. Shea, Dong-Wouk Park

## Abstract

Brighter nights predict cardiometabolic disease and death, and in type 2 diabetes, higher resting heart rate predicts mortality. We examined light during sleep, nocturnal heart rate, and glucose in 1,743 adults in the Artificial Intelligence Ready and Equitable Atlas for Diabetes Insights (AI-READI), from no diabetes to insulin-treated type 2 diabetes, using about 10 days of home light sensing, wrist-worn heart rate, and blinded continuous glucose monitoring. Homes with the sensor outside the bedroom were a negative control for factors shared across rooms. Heart-rate analyses were exploratory. Compared with adults without diabetes, insulin-treated adults had a 7.7 beats/min higher lowest sleeping heart rate (95% confidence interval 5.9 to 9.4), weaker heart-rate dipping, and 14.2 percentage points more of the sleep period with bedroom light. Within nights, heart rate was higher in lit than nearby dark sleep minutes, by 1.6 beats/min more with bedroom than other-room sensors (1.0 to 2.3), including in medication-treated type 2 diabetes. Glucose, the primary outcome, rose 0.036 and 0.034 mmol/l per 10 percentage points lit with bedroom and other-room sensors (difference 0.001, −0.036 to 0.038). Light, waking, or both may explain the bedroom heart-rate difference, and trials could test whether darker bedrooms lower nocturnal heart rate.

## Introduction

Light is the main signal that aligns the circadian system, which coordinates sleep, hormone secretion, and tissue metabolism [1–4]. Light at night can disturb this alignment, and growing evidence links it to metabolic and cardiovascular disease. In a laboratory study, one night of sleep under moderate (100 lx) room light raised nocturnal heart rate and next-morning insulin resistance compared with sleep in dim light [5]. In about 85,000 UK Biobank participants, wrist-measured light at night predicted incident type 2 diabetes [6]. In older adults, light at night has been associated with obesity, diabetes, and hypertension [7, 8], and bedroom light at night with higher night-time blood pressure [9]. Brighter nights have also been linked to incident cardiovascular disease [10] and to adverse cardiac structure and function on magnetic resonance imaging [11]. In about 89,000 UK Biobank participants, brighter nights also predicted death from any cause, and more strongly from cardiometabolic causes [12]. In US adults, a smaller difference between daytime and night-time light exposure was associated with higher cardiovascular mortality [13]. In type 2 diabetes, a higher resting heart rate predicts cardiovascular complications and death [14], and cardiac autonomic dysfunction predicts death [15]. More broadly, a higher night-time heart rate [16] and blunted nocturnal dipping of heart rate [17, 18] predict cardiovascular events.

The American Heart Association has called for research on modifiable circadian risk factors such as light at night [19]. However, most of this evidence comes from cohort studies that compare different people. Although these studies adjust for known risk factors [10], people who sleep with more light may also differ in sleep timing, duration, disruption, disease severity and treatment, nocturia, neuropathy, vision, fear of nocturnal hypoglycemia, or chronotype [7]. Reverse causation and confounding therefore remain plausible, and a single measure of light at night mixes later bedtimes, light across the sleep period, and lights switched on during broken sleep.

Light could affect glucose regulation and the heart through three routes. First, light reaching the retina signals through melanopsin-containing ganglion cells to the hypothalamic clock [4], which controls hepatic glucose production through sympathetic nerves [20]. In rats, light at night acutely impairs glucose tolerance, depending on its timing, intensity, and wavelength [21]. In the laboratory study in humans, light lowered heart-rate variability without changing melatonin, and the authors attributed the insulin resistance to sympathetic activation [5]. At home, higher cardiac vagal tone during sleep has been associated with more stable overnight glucose [22]. Because sympathetic activation also raises heart rate [23], heart rate during sleep can mark this route alongside glucose. Second, light may lighten sleep, as it did in the laboratory study [5], or wake the sleeper, and arousal itself raises heart rate. Third, over days, evening light suppresses melatonin [24] and can shift the hypothalamic clock later [4], and circadian misalignment impairs glucose tolerance [25, 26].

Comparing each person’s nights, and minutes within nights, with one another (an intra-individual design) can assess short-term associations while accounting for stable differences between participants. Light recorded outside the bedroom can then serve as a negative control [27]: it probably does not reach the sleeper’s eyes but shares the circumstances of the night, such as a late household evening, getting up, or illness. To our knowledge, no study has combined home light sensing, wearable sleep and heart-rate tracking, and continuous glucose monitoring (CGM) over many nights across the type 2 diabetes spectrum.

We analyzed about 10 days of concurrent home light sensing, wrist tracking, and CGM in adults recruited in four groups defined by diabetes status and treatment in the Artificial Intelligence Ready and Equitable Atlas for Diabetes Insights (AI-READI) [28, 29]. Our aims were to: (1) compare evening light, light during sleep, sleep timing, and nocturnal heart rate across these groups, (2) test whether evening timing and light during sleep are associated with glucose intra-individually, using sensors in other rooms as a negative control, and (3) relate light at night to heart rate during sleep, acutely and habitually. We hypothesized that if light acts on the sleeper through the sympathetic or arousal routes, which act within minutes to hours, glucose and heart rate would be higher on lit nights and at light-on, especially with bedroom light. Glucose was the primary outcome, and heart rate was an exploratory secondary outcome, analyzed after the glucose results.

## Methods

### Study population

AI-READI is a cross-sectional study of adults aged 40 years and older across three US sites (Seattle, Washington; San Diego, California; and Birmingham, Alabama). AI-READI balanced recruitment by sex, race, and ethnicity within each of four groups defined by diabetes status and treatment: no diabetes, prediabetes or lifestyle-controlled type 2 diabetes, type 2 diabetes treated with oral or non-insulin injectable medication, and insulin-treated type 2 diabetes [30]. At the clinic visit, participants had an electrocardiogram, blood and urine sampling, and vision testing, and took home a light sensor, a wrist-worn tracker, and a CGM for about 10 days. Each participant had their own sensor, so each home corresponds to one participant.

We used AI-READI version 3.0.0 [28] and analyzed every eligible participant. There was no sample-size calculation. Sex, race, ethnicity, medications, and ZIP code are held under controlled access and were not available for this analysis.

### Ethics approval and consent

AI-READI was approved by the University of Washington Institutional Review Board (STUDY00016228), with reliance agreements with the institutional review boards of the University of Alabama at Birmingham and the University of California, San Diego, and written informed consent was obtained from all participants [30]. The Oregon Health & Science University Institutional Review Board determined that this secondary analysis of de-identified data is not human subjects research (STUDY00030782). All methods were performed in accordance with relevant guidelines and regulations and with the AI-READI data use license.

### Home light sensing

Each home received a custom environmental sensor (LeeLab Anura) with an 11-channel spectral sensor (ams AS7341) that sampled every 5 s and recorded relative intensity units (Supplementary Information). Participants were asked to place the device in a frequently used room. Its location, recorded as free text on the device-return form, was grouped by keyword rules (Supplementary Table S1).

A sample was classified as lit when the summed visible signal exceeded three times the summed quantization step of the visible channels. Readings taken while the device’s own display was on were excluded, and a light measure for any period counted only if at least 80% of the expected readings were recorded. Missing time was not counted as dark (Supplementary Information).

### Evening light

Evening was defined as the period from local civil dusk (sun 6° below the horizon) to midnight. Evening eligibility required ≥80% of expected samples and ≥10 lit minutes, and we included homes with ≥5 eligible evenings. For each evening, we derived lights-off time (the last lit moment before 04:00 after 5-min smoothing), lit minutes in the first 3 h after dusk, and median brightness while lit. Evenings still lit at 04:00, or with less than 80% of expected readings overnight, had no lights-off time. Usual lights-off was the median over the remaining evenings, and 85 participants had none.

### Sleep and light during sleep

Sleep, heart rate, steps, and stress score were obtained from Garmin vívosmart 5 wrist-worn trackers. Stage records (light, deep, rapid eye movement [REM], awake) separated by ≤60 min were merged into episodes, and the longest episode of ≥3 h per night was designated as main sleep, from which we derived onset, wake time, total sleep, and wake after sleep onset (time scored awake within the sleep period). An established accelerometer method merges gaps and selects the sleep period in the same way [31].

Light during sleep was defined as the share of lit samples within each main sleep episode (from onset to wake, so including time awake within it), only counting samples taken when the sun was more than 6° below the horizon, to exclude dawn daylight. We calculated this measure across the whole episode and across only the first 5 h after onset, a span covered by 92% of main sleep periods, so that most nights contributed the same span, ending before waking and the early-morning rise in glucose. On the 8% of nights with a shorter sleep period, light was measured until waking, but glucose was measured over the full 5 h. Sensitivity analyses excluded these nights. First light-on was defined as the start of the first continuous lit period lasting ≥2 min. Brightness during sleep was the mean of the summed visible-channel readings over all valid night samples in the period, lit or dark, on a log10 scale with a floor of 10⁻⁵.

### Glucose and clinical measures

Participants wore a blinded Dexcom G6 CGM, which recorded interstitial glucose every 5 min without displaying readings or alerts. The first 24 h of wear, which included the clinic visit, was excluded. We first analyzed mean glucose from 00:00 to 06:00. Because this fixed-clock period includes time awake on late nights, we added mean glucose in the first 5 h after sleep onset as the main outcome. Both are reported, with glucose in the first 4 h after waking (Fig. 1). Each glucose window counted only if it held at least 70% of its expected 5-min readings, and a night entered the analysis only if its 00:00–06:00 window did. Window means used the readings present, without interpolation, and readings reported as low or high were set to 2.2 and 22.2 mmol/l (40 and 400 mg/dl).

**Figure 1.**
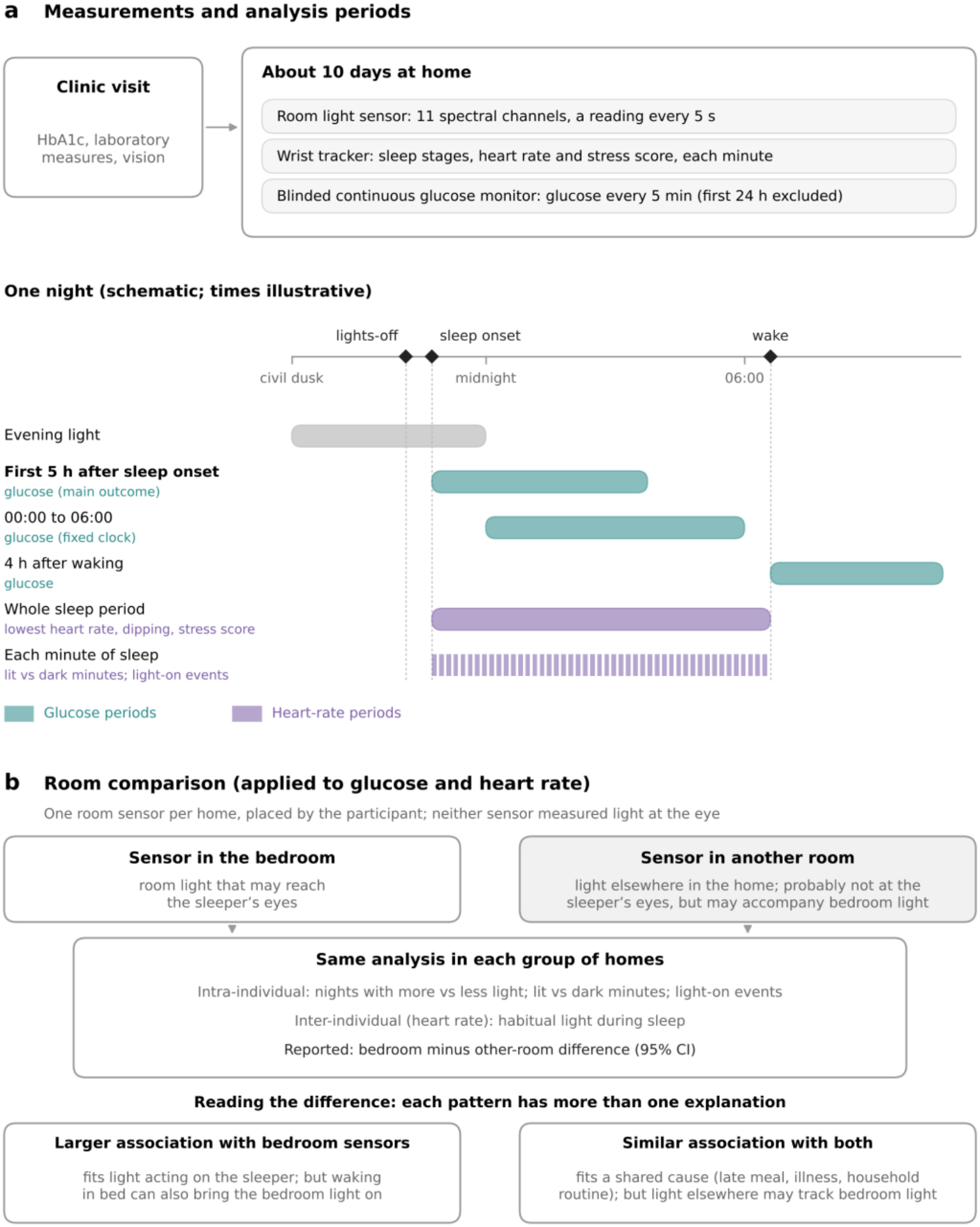
Study design. (a) Timeline of the clinic visit and about 10 days of concurrent home light sensing, wrist tracking, and CGM, showing the evening period (civil dusk to midnight), the sleep period, the glucose periods (first 5 h after sleep onset, 00:00–06:00, 4 h after waking), and the heart-rate periods (whole sleep period and each minute of sleep). (b) The room comparison (bedroom vs other-room sensor) and what a difference between rooms can and cannot show. Each home had one room sensor, placed by the participant. Neither sensor measured light at the eye, and light in another room may accompany unmeasured bedroom light.

The analysis plan was not preregistered. We defined a glucose low as <3.9 mmol/l (70 mg/dl) and a level 2 low as <3.0 mmol/l (54 mg/dl), each for ≥15 min of consecutive readings with no gap longer than 6 min [32].

### Statistical analysis

Inter-individual analyses compare different participants, whereas intra-individual analyses compare a participant’s nights with one another. Each model used the participants or nights with complete data for its variables. Reporting follows the Strengthening the Reporting of Observational Studies in Epidemiology (STROBE) guideline [33] (checklist in the Supplementary Information).

#### Inter-individual

Person-level evening light, sleep, and nocturnal heart-rate outcomes (medians over eligible evenings or over at least 3 main sleep episodes) were compared across the four groups with linear regression adjusted for age, site, season, and sensor room, with heteroskedasticity-robust standard errors. Trend was tested with group as an ordinal term. Light during sleep was analyzed in homes with a bedroom sensor.

#### Intra-individual

Nightly glucose was regressed on nightly exposure with person-fixed effects (each night centered on the person’s own mean). The model adjusted for weekend nights (Friday, Saturday) and night of wear, with standard errors clustered by person, in people with ≥4 usable nights. Exposures were lights-off time, lit minutes after dusk, sleep onset, total sleep, and the lit share and brightness of the first 5 h of sleep. Sensitivity analyses restricted the sample to nights with a sleep period of at least 5 h or to nights with both glucose outcomes. A third sensitivity analysis adjusted for same-evening glucose (18:00–24:00), which can overlap early sleep. Bedroom and other-room estimates came from independent homes and were compared with a z test. Differences were computed before rounding.

#### Negative control and mechanism tests

As a negative control [27], models of light during sleep were repeated in homes with a sensor outside the bedroom. The sensor recorded light elsewhere in the home while the participant slept. This light probably did not reach the sleeper’s eyes, although whether it was visible from the bed, or accompanied by unmeasured bedroom light, is unknown. Because the negative control showed an association, we added four exploratory tests of mechanism around light-on events (Supplementary Information).

#### Inter-individual glycemic measures

Glycated hemoglobin (HbA1c), visit glucose, and C-peptide were each regressed on five person-level exposures (lit minutes after dusk, lights-off time, sleep duration, sleep midpoint, and night-to-night variability in sleep timing), adjusted for age, body mass index (BMI), diabetes group (recruitment was stratified by group), site, and season, with Bonferroni correction across the 15 models.

#### Exploratory secondary analyses

After the glucose analyses, we examined heart rate during sleep, daytime light, confounder and pathway adjustments, and cardiovascular markers (Supplementary Information). The stress score is Garmin’s proprietary 0–100 index, computed from heart-rate variability while the wearer is inactive [34]. Higher scores mean lower variability. The lowest sleeping heart rate was the 5th percentile, and the heart-rate spread the standard deviation (SD), of minute heart rate during sleep. Dipping was sleeping divided by daytime (10:00 to 20:00) heart rate. Within nights, mean heart rate in all lit minutes of sleep was compared with that in nearby dark minutes (within 30 min of any lit minute, counting only minutes scored asleep and without steps), giving one difference per night. To check timing, we also took dark minutes within 15 or 60 min, removed a straight-line drift across the compared minutes, compared lit minutes with the dark minutes before and after them on nights with both, and separated lit minutes in the first 10 min after the last dark minute from later ones (Supplementary Table S6). Because sensor room differed by site, we compared the nightly lit–dark differences between bedroom and other-room sensors after adding site, and then site, season, diabetes group, and age, to the model, estimated this room contrast within each site, and tested a room × site interaction (Supplementary Table S11). Movement in the 10 min before and after each light-on was classed as steps (any step), still by tracker criteria (no steps, and at least 80% of minutes scored asleep with a valid stress score), or uncertain (neither), a group that may include movement in bed, because invalid stress values include a code unofficially described as large motion (Supplementary Information). In both analyses, standard errors were clustered by participant. The q values are Benjamini–Hochberg false-discovery-rate-adjusted p values [35], corrected together across the 39 exposure–outcome pairs of the main between-person cardiovascular model (light during sleep, lights-off, and lit minutes after dusk, each against five night-time heart-rate markers and eight clinic cardiovascular measures) and separately across the 15 pairs of the HbA1c-adjusted model (Supplementary Table S7). Between-person heart-rate associations were further adjusted for daily steps, oxygen desaturation during sleep (from wrist oximetry, which is not validated for this use and does not capture sleep apnea), and depression score, and the stress-score association was adjusted for the lowest sleeping heart rate (Supplementary Table S9). The diabetes-group differences in Table 2 were further adjusted for BMI and the same covariates (Supplementary Table S10). To relate these heart-rate outcomes to diabetes, the within-night difference was estimated in the two medication-treated groups and compared with the other two groups, and between-person associations were adjusted for HbA1c and estimated within the medication-treated groups. Habitual exposures were scaled per SD across the homes in each analysis: bedroom-sensor homes in the Results, and all homes in the room comparison of Fig. 4.

### Use of a large language model

Claude (Anthropic), a large language model, was used to help write the analysis code and to edit wording. All figures were drawn by that code from the study estimates. No image was generated by an AI tool. No participant-level AI-READI data were entered into the model, which saw only code and aggregate estimates. The authors checked all outputs and take responsibility for the content.

## Results

### Participants

Of 2,231 homes with sensor data, 1,743 homes had at least five eligible evenings (Table 1, with analysis samples in Supplementary Table S3). The sensor was in a living room in 809 homes (46%) and a bedroom in 722 (41%).

**Table 1.** Characteristics of participants with home light data, by diabetes group.

| Characteristic | No diabetes | Prediabetes / lifestyle | Oral or non-insulin | Insulin |
|---|---|---|---|---|
| Homes, n | 605 | 425 | 520 | 193 |
| Age, years, median (IQR) | 60 (50–69) | 60 (50–69) | 62 (54–69) | 61 (52–70) |
| Sensor in bedroom, % | 39.7 | 41.4 | 43.7 | 40.9 |
| Season of recording, % winter | 34.7 | 28.9 | 23.7 | 27.5 |
| BMI, kg/m², median (IQR) | 26.6 (23.8–31.3) | 27.7 (24.6–32.6) | 30.2 (26.0–35.6) | 31.8 (27.9–38.2) |
| HbA1c, mmol/mol, median (IQR) | 37 (34–39) | 40 (38–42) | 46 (41–52) | 53 (45–63) |
| HbA1c, %, median (IQR) | 5.5 (5.3–5.7) | 5.8 (5.6–6.0) | 6.4 (5.9–6.9) | 7.0 (6.3–7.9) |
| Lights-off, median (IQR) | 22:40 (21:53–23:45) | 22:48 (21:51–23:47) | 22:58 (22:02–00:05) | 23:13 (22:02–00:13) |
| Lit min, first 3 h after dusk, median (IQR) | 136 (67–180) | 127 (66–180) | 141 (74–180) | 160 (90–180) |

Included homes. BMI was missing for 4 participants and HbA1c for 45.

The Garmin devices recorded 19,249 main sleep episodes from 2,095 people. Median sleep onset was 23:06, wake time 06:51, and total sleep 6.0 h. CGM data overlapped with eligible evening light exposure on 13,129 nights in 1,713 people.

### Light, sleep, and the sleeping heart across diabetes groups

From no diabetes to insulin-treated diabetes, evenings were later and longer, and with insulin treatment, evenings were dimmer (Table 2). Lights-off was 17 min later with oral or non-insulin treatment and 24 min later with insulin than without diabetes (p for trend <0.001). Sleep onset and waking were 28 and 26 min later with insulin, respectively, and total sleep was 23 to 28 min shorter with treatment, mainly through more time scored awake after sleep onset (Table 2).

**Table 2.** Light, sleep, and nocturnal heart rate by diabetes group: adjusted differences from no diabetes.

| Outcome (n) | Prediabetes / lifestyle | Oral or non-insulin | Insulin | p for trend |
|---|---|---|---|---|
| Lights-off, min (1658) | 0.7 (−11.1 to 12.4) | 16.5 (4.3 to 28.8) | 23.7 (7.2 to 40.3) | <0.001 |
| Sleep onset (Garmin), min (1512) | 10.2 (−1.3 to 21.7) | 12.5 (−0.2 to 25.1) | 28.0 (6.8 to 49.1) | 0.003 |
| Wake time (Garmin), min (1512) | 0.4 (−11.6 to 12.4) | 10.4 (−2.2 to 23.1) | 26.3 (5.1 to 47.5) | 0.006 |
| Sleep period, onset to wake (Garmin), min (1512) | −9.2 (−18.9 to 0.5) | −5.5 (−15.3 to 4.3) | −8.5 (−23.6 to 6.6) | 0.202 |
| Total sleep (Garmin), min (1512) | −6.9 (−16.3 to 2.4) | −22.8 (−32.5 to −13.2) | −27.7 (−42.0 to −13.3) | <0.001 |
| Wake after sleep onset (Garmin), min (1512) | −1.0 (−7.9 to 6.0) | 15.3 (8.4 to 22.2) | 18.9 (9.2 to 28.5) | <0.001 |
| Lit minutes, first 3 h after dusk (1743) | 0.0 (−6.8 to 6.8) | 4.7 (−1.9 to 11.3) | 11.6 (2.6 to 20.6) | 0.011 |
| Evening brightness, % (1743) | −11.3 (−27.0 to 7.9) | −8.4 (−24.3 to 10.7) | −24.6 (−42.0 to −2.1) | 0.061 |
| Lit share of the sleep period, percentage points (582) | −1.6 (−5.6 to 2.3) | 6.7 (1.4 to 12.0) | 14.2 (4.4 to 24.0) | <0.001 |
| Brightness during sleep, log10 units (582) | −0.07 (−0.28 to 0.13) | 0.10 (−0.12 to 0.32) | 0.46 (0.13 to 0.78) | 0.011 |
| Lowest sleeping heart rate, beats/min (1426) | 0.32 (−0.79 to 1.43) | 5.33 (4.20 to 6.46) | 7.69 (5.94 to 9.43) | <0.001 |
| Heart-rate dipping, sleeping ÷ daytime × 100 (1425) | 0.20 (−0.76 to 1.16) | 3.18 (2.21 to 4.15) | 5.45 (4.15 to 6.75) | <0.001 |
| Stress score during sleep, points (1467) | 0.18 (−2.57 to 2.92) | 11.45 (8.65 to 14.24) | 15.32 (11.19 to 19.44) | <0.001 |

Adjusted for age, site, season, and sensor room (for light during sleep, age, site, and season in bedroom-sensor homes only). Values are differences (95% CI) unless stated. Heart-rate markers are each person’s median over at least 3 nights. Dipping is sleeping ÷ daytime heart rate × 100, so higher values mean less dipping. The lowest sleeping heart rate is the 5th percentile of minute heart rate during sleep. Differences in median sleep period need not equal differences in median wake time minus median sleep onset.

Among 582 people with a bedroom sensor and ≥3 nights, most had a median lit share of zero (interquartile range [IQR] 0.0 to 2.3% of the sleep period). However, the median lit share was ≥10% of the sleep period in 17.2% and at least half of it in 9.5%. A median lit share of ≥10% was seen in 28.6% with insulin treatment and 13.5% without diabetes (Supplementary Table S5).

Relative to people with no diabetes, the lit share was 14.2 percentage points higher with insulin treatment (95% confidence interval [CI] 4.4 to 24.0, p<0.01) and 6.7 points higher with oral or non-insulin treatment (1.4 to 12.0, p for trend <0.001). Light during sleep was also brighter in the insulin group (about 2.9-fold in relative sensor units, 1.3 to 6.0).

Nocturnal heart rate followed the same gradient as light during sleep (Table 2). Compared with no diabetes, the lowest sleeping heart rate was similar with prediabetes or lifestyle-controlled type 2 diabetes (0.3 beats/min, −0.8 to 1.4) but 5.3 beats/min higher (4.2 to 6.5) with oral or non-insulin treatment and 7.7 higher (5.9 to 9.4) with insulin (both p<0.001). Heart-rate dipping was 3.18 percentage points weaker (2.21 to 4.15) and 5.45 weaker (4.15 to 6.75) in these two groups (both p<0.001), and the stress score was higher (p for trend <0.001 for each). The two medication-treated groups, which had the most light during sleep, thus also had the highest nocturnal heart rate and the weakest dipping. In the 1,135 to 1,171 participants with data on BMI, daily steps, oxygen desaturation during sleep, and depression score, adjustment for BMI reduced these differences by 16% to 27% (with insulin, lowest sleeping heart rate 6.8 beats/min higher, 4.8 to 8.7), and further adjustment for the other three changed them little (Supplementary Table S10).

### Intra-individual evening timing and glucose

On nights when lights went off 1 h later than usual, glucose from 00:00 to 06:00 was 0.027 mmol/l higher (0.011 to 0.044), but glucose in the first 5 h after sleep onset was not (−0.016 mmol/l, −0.038 to 0.005, Fig. 2). The contrast held on the same 8,185 nights, on nights with a sleep period of at least 5 h, and in a sensitivity analysis adjusted for same-evening glucose (Supplementary Information). Results for total sleep and sleep onset are in the Supplementary Information.

**Figure 2.**
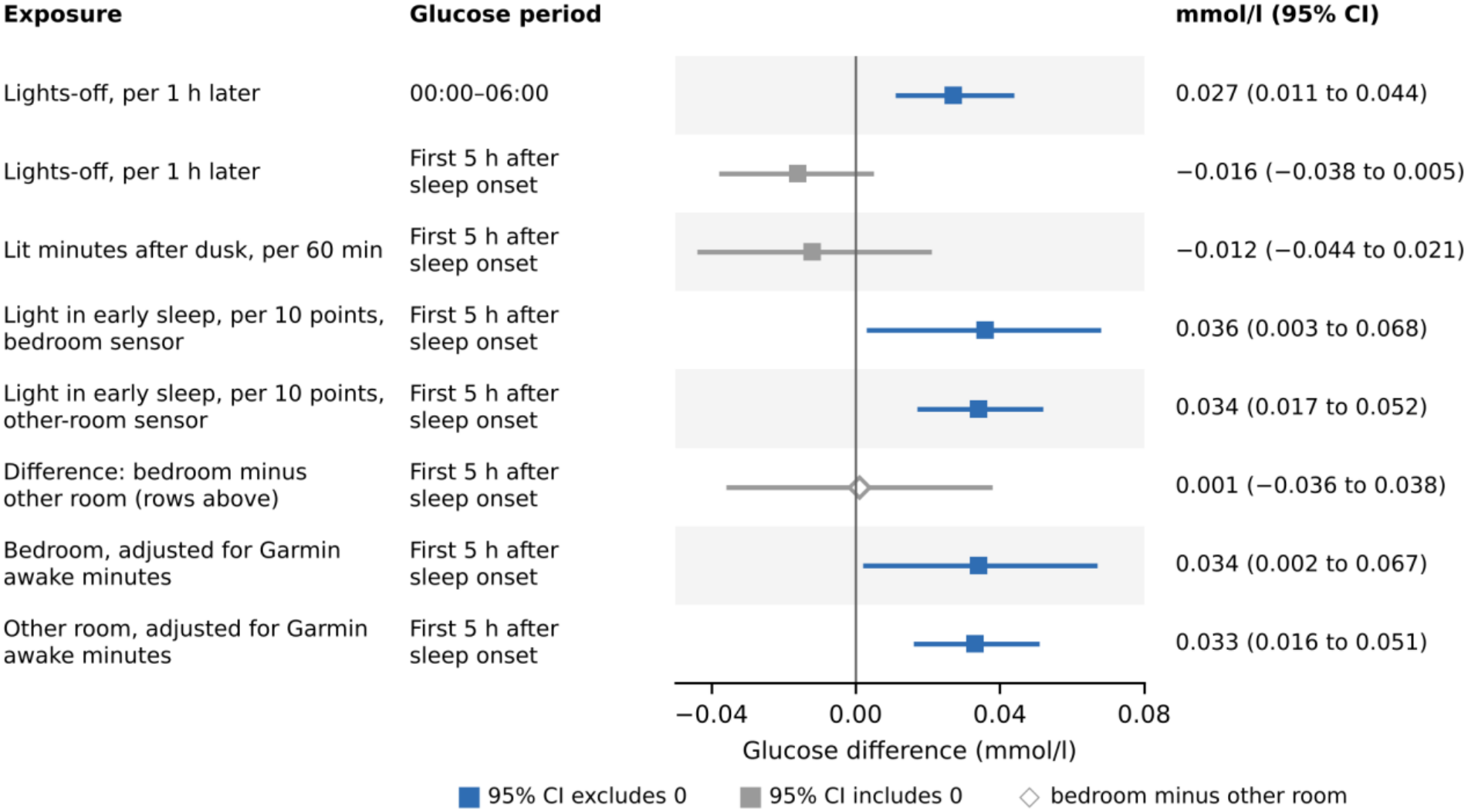
Intra-individual associations with glucose during sleep. Forest plot of estimated differences in glucose (mmol/l) for each exposure, comparing each person’s nights with their own other nights. Exposures: lights-off time (per 1 h later), lit minutes after dusk (per 60 min), and light in early sleep (per 10 points). Light in early sleep is shown separately for bedroom and other-room sensors, for both standard and Garmin-adjusted estimates. The open diamond gives the bedroom minus other-room difference between the two standard estimates, which come from independent sets of homes. Lights-off is shown for both glucose periods (00:00–06:00 and the first 5 h after sleep onset). The other exposures are related to glucose in the first 5 h after sleep onset. Squares are point estimates and horizontal lines 95% confidence intervals. Blue: 95% CI excludes 0. Grey: 95% CI includes 0.

### Intra-individual light during sleep and glucose: negative control

More light in the first 5 h of sleep was associated with slightly higher glucose in the first 5 h after sleep onset: +0.036 mmol/l per 10 percentage points lit (0.003 to 0.068, 511 people, 3,605 nights). The negative control showed a similar association: when the sensor was outside the bedroom, the estimate was +0.034 (0.017 to 0.052, 806 people, 5,890 nights). The bedroom minus other-room difference was 0.001 mmol/l (−0.036 to 0.038, p=0.96, Fig. 2). Results were similar for brightness and for sleep periods of at least 5 h (Supplementary Information).

### Mechanism tests

We identified 632 light-on events at least 60 min after sleep onset (295 bedroom, 337 other-room). In the 293 participants (451 events) with CGM data and nights without light for comparison, glucose in the hour before and after light-on did not differ from those nights after correction across time points (Supplementary Fig. S1 and Supplementary Table S2). The tracker recorded an awakening within 10 min of light-on less often than at random times (35.9% vs 42.5% with bedroom sensors, Supplementary Table S2). Adjusting for awake minutes left the association between light and glucose unchanged (Fig. 2). Only 5 of 622 light-on events in participants with CGM data followed a glucose low (Supplementary Information).

### Glucose and laboratory measures, inter-individual

Across people with a bedroom sensor, light during sleep was not associated with HbA1c, visit glucose, or mean glucose during sleep (Supplementary Information). Among the 15 inter-individual glycemic models, adjusted for group, later usual lights-off was associated with higher HbA1c (0.067 SD per SD, p=0.001) and visit glucose (0.069, p=0.002), longer usual sleep with lower HbA1c (−0.079, p<0.001), and, unexpectedly, more night-to-night variability in sleep timing with lower visit glucose (−0.041, p=0.002), all passing Bonferroni correction for 15 tests (Supplementary Table S8).

In an exploratory follow-up, the lights-off association persisted after adjustment for usual sleep onset or duration and was similar with other-room sensors. Usual sleep onset was not associated with HbA1c (Supplementary Information).

### Light during sleep and the sleeping heart (exploratory)

#### Heart rate during sleep

Across nights, heart rate in the first 5 h of sleep rose similarly with light in bedrooms and other rooms (+0.19 and +0.21 beats/min per 10 percentage points, difference −0.02, −0.22 to 0.18, Supplementary Information). Within nights, heart rate during sleep was 1.7 beats/min higher (1.1 to 2.3, 289 adults, 675 nights) in lit than in nearby dark minutes with bedroom sensors, but 0.1 higher (−0.3 to 0.4, 448 adults, 1,058 nights) with other-room sensors. The lit–dark difference was 1.6 beats/min (1.0 to 2.3, p<0.001) larger with bedroom sensors. Adjustment for site left this bedroom excess at 1.6 beats/min (1.0 to 2.3), and further adjustment for season, diabetes group, and age gave 1.5 (0.9 to 2.2). It was positive at each of the three sites (room × site interaction p=0.82, Supplementary Table S11). In medication-treated type 2 diabetes (113 adults with bedroom and 179 with other-room sensors), the lit–dark difference was 1.2 beats/min (0.4 to 2.1, p=0.006) larger with bedroom sensors, and its difference from the other two groups combined was imprecise (−0.7, −2.0 to 0.6). In mid-sleep minutes when the sleeper was still by tracker criteria, the lit–dark difference was 2.0 beats/min (1.4 to 2.6) with bedroom and 0.8 (0.4 to 1.3) with other-room sensors, 1.2 (0.4 to 1.9) larger with bedroom sensors, and 0.9 (−0.1 to 1.9) larger in medication-treated type 2 diabetes (74 adults with bedroom and 125 with other-room sensors, Supplementary Information). The bedroom excess was between 1.4 and 1.7 beats/min with dark minutes taken within 15 or 60 min or after removal of a straight-line drift (0.7 to 1.4 in still mid-sleep minutes). It was 1.2 (0.3 to 2.1) in lit minutes within 10 min after the last observed dark minute and 1.3 (0.6 to 2.0) in lit minutes more than 10 min after it (1.4, 0.5 to 2.3 in still mid-sleep minutes), estimates from overlapping but different sets of nights. On nights with dark minutes both before and after the lit minutes (150 adults with bedroom and 187 with other-room sensors), the excess was smaller (0.9, −0.3 to 2.0): heart rate in lit minutes exceeded that in the preceding dark minutes similarly in both locations (difference 0.3, −1.1 to 1.7) but exceeded that in the following dark minutes more with bedroom sensors (1.5, 0.2 to 2.7, Supplementary Table S6).

#### Heart rate at light-on

In 147 bedroom events (95 adults) and 189 other-room events (135 adults, Fig. 3), heart rate was already rising slightly before the light came on, similarly in both room groups (difference −0.1, −0.8 to 0.6). Over the first 10 min after light-on, heart rate rose by 4.3 beats/min (2.8 to 5.8) with bedroom light and 1.2 (0.4 to 1.9) with light elsewhere, a bedroom excess of 3.1 beats/min (1.4 to 4.7). The excess was 4.0 beats/min (1.3 to 6.7) in events with steps (51 bedroom and 48 other-room events) and 2.4 (0.4 to 4.4) in events without steps (96 and 141). Within the latter, it was 3.7 (0.1 to 7.3) when movement was uncertain (51 and 49) and 0.6 (−1.0 to 2.2) when the sleeper was still and scored asleep (45 bedroom events in 31 adults and 92 other-room events in 68 adults). By contrast, glucose around light-on did not differ from the same participants’ nights without light (Supplementary Fig. S1).

**Figure 3.**
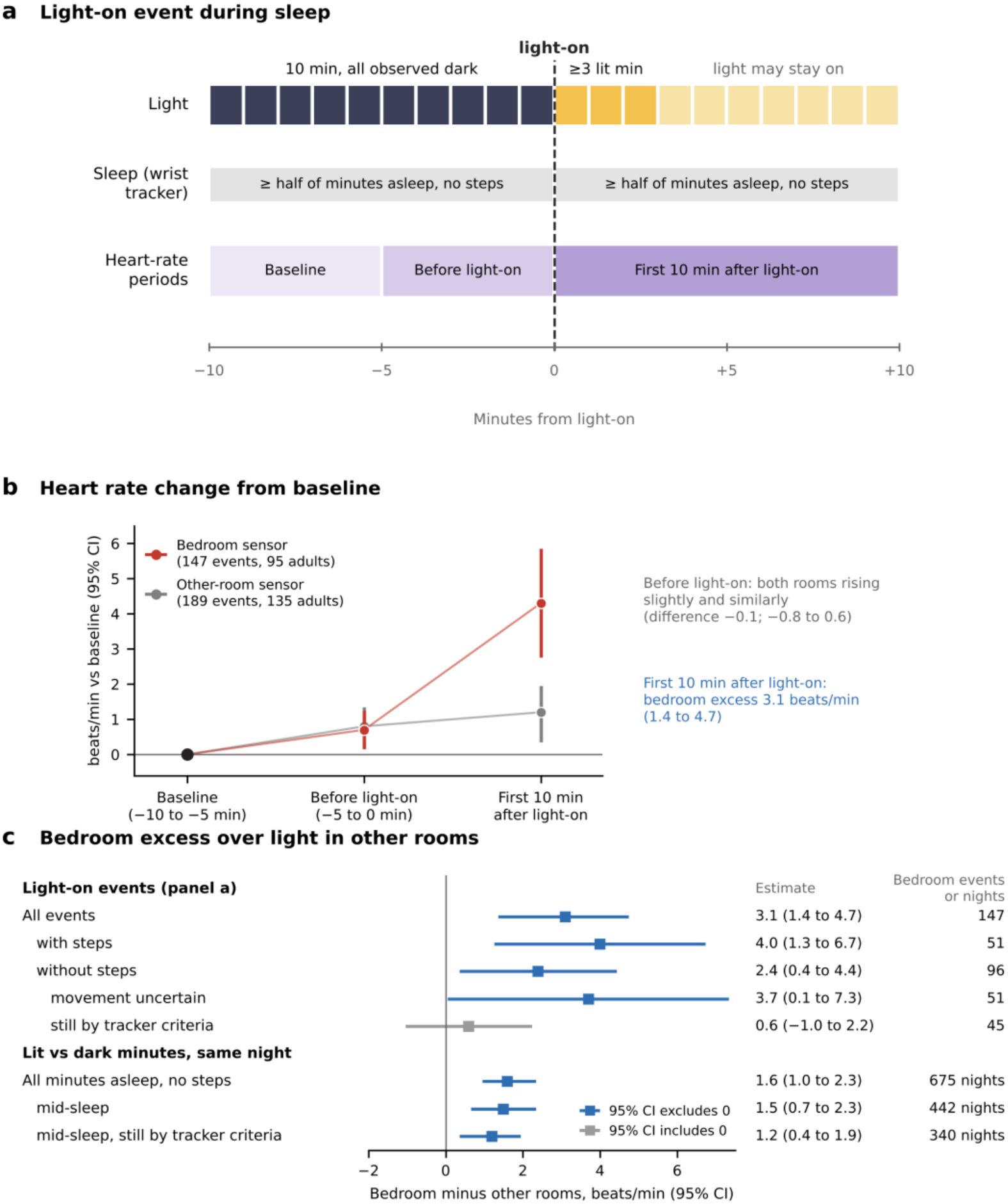
Heart rate in lit and dark sleep minutes and around light-on. (a) Definition of a light-on event: at least 3 min of light-on following 10 min that were all observed dark. At least half of the 10 minutes before light-on and at least half of the first 10 minutes after light-on had to be scored asleep without steps. Heart rate was averaged over three periods: baseline (10 to 5 min before light-on), before light-on (5 to 0 min before light-on), and the first 10 min after light-on. (b) Mean change in heart rate from baseline (95% CI), for events recorded by bedroom sensors (147 events in 95 adults) and by sensors in other rooms (189 events in 135 adults). (c) Bedroom excess over other rooms: the difference between bedroom and other-room sensors in the heart-rate change at light-on (beats/min, 95% CI). Estimates are shown for all events and for events grouped by movement in the 10 min before and after light-on: with steps, without steps, and, within the latter, movement uncertain or still by tracker criteria (no steps, and at least 80% of minutes scored asleep with a valid stress score). Each movement subgroup compares bedroom with other-room events of the same kind: 51 and 48 events with steps and 96 and 141 without steps (movement uncertain 51 and 49, still 45 and 92). The bottom three rows are a separate analysis that does not use light-on events: heart rate in lit minutes versus dark minutes within 30 min of any lit minute on the same night, in all minutes scored asleep without steps, in mid-sleep minutes, and in mid-sleep minutes when the sleeper was still by tracker criteria. Right: number of bedroom events (or nights). Blue: 95% CI excludes zero. Grey: 95% CI includes zero.

#### Habitual light, HbA1c, and nocturnal heart-rate markers

Among homes with bedroom sensors, more habitual light during sleep was associated with weaker heart-rate dipping (the fall from daytime to sleeping heart rate, 0.8 percentage points per SD, 0.2 to 1.4, q=0.04), a higher Garmin stress score (+2.7 points per SD, 0.7 to 4.6, q=0.04), a higher lowest sleeping heart rate (+1.4 beats/min per SD, 0.5 to 2.3, q=0.02), and a larger heart-rate spread (Fig. 4b). After adjustment for HbA1c, these associations were similar, so HbA1c did not account for them: dipping 0.9 (0.3 to 1.5, p=0.004, q=0.01), stress score 2.5 (0.6 to 4.4, p=0.01, q=0.02), and lowest heart rate 1.3 (0.4 to 2.2, p=0.005, q=0.01). Adding usual time awake after sleep onset changed them little (Supplementary Information). In the 395 participants with daily steps, oxygen desaturation during sleep, and depression score, adding these also changed them little: the estimate for the lowest sleeping heart rate was 1.8 beats/min per SD without them and 1.6 (0.7 to 2.6) with them, or 1.7 and 1.6 with HbA1c (Supplementary Table S9). After adjustment for the lowest sleeping heart rate, the stress-score association attenuated to near zero (0.0 points per SD, −1.1 to 1.1, 537 participants). In medication-treated type 2 diabetes, the HbA1c-adjusted estimates pointed in the same direction: dipping 0.7 (0.1 to 1.4), stress score 1.8 (−0.4 to 4.0), and lowest heart rate 1.0 (−0.1 to 2.1), as shown in the Supplementary Information. In a person-level negative control (Fig. 4, separate models not adjusted for HbA1c and scaled per SD across all homes), dipping was similarly associated with light in homes with other-room sensors, and the lowest sleeping heart rate about half as strongly. Habitual daytime indoor light was not associated with the lowest heart rate, dipping, or stress score (Fig. 4, with clinic measures in the Supplementary Information). Later usual lights-off, which was associated with higher HbA1c, was also associated with the same heart-rate markers (lowest sleeping heart rate +1.1 beats/min per SD, 0.6 to 1.6, q<0.001), and neither light during sleep nor lights-off was associated with breathing rate during sleep (all 54 between-person estimates in Supplementary Table S7).

**Figure 4.**
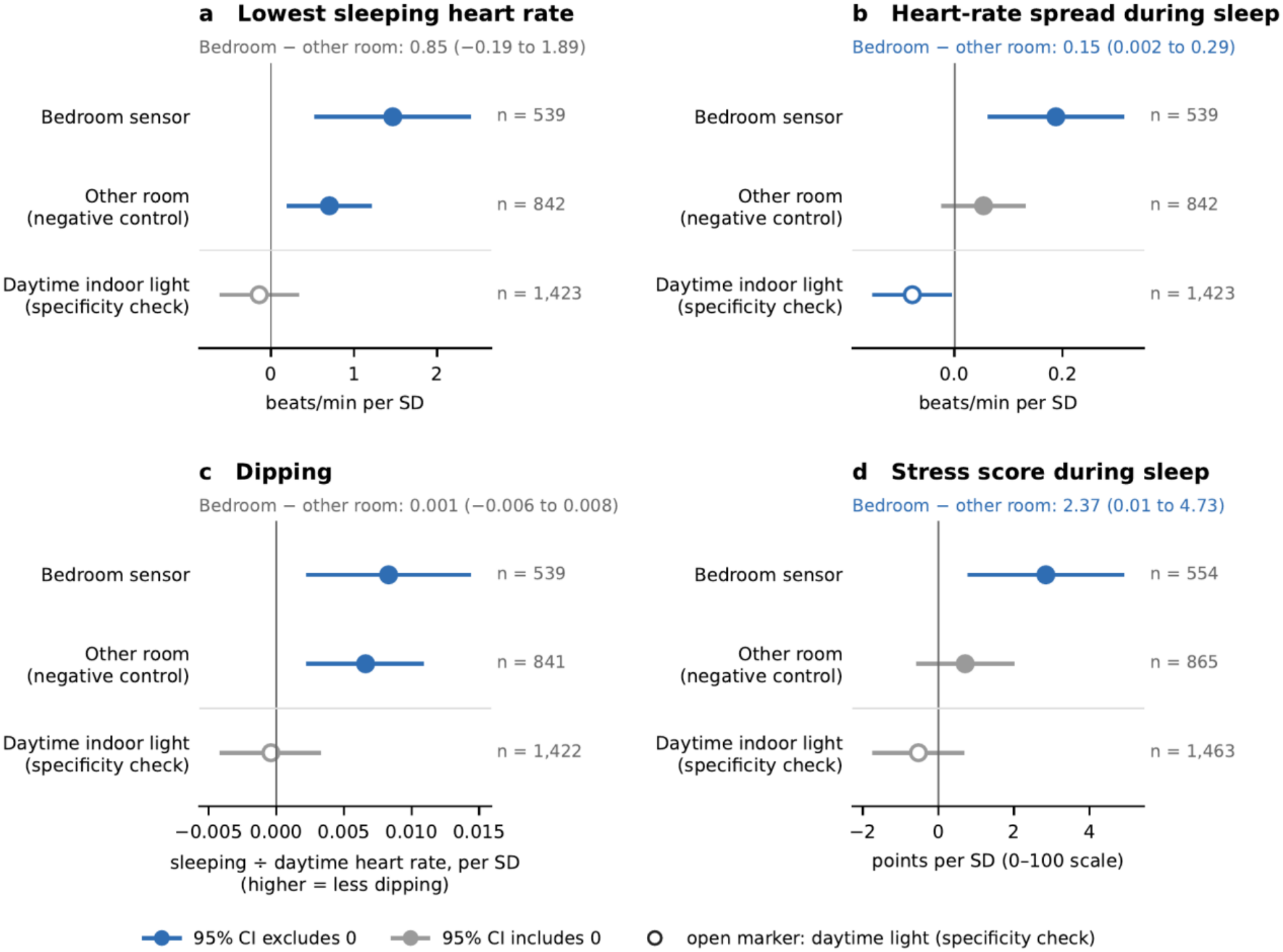
Habitual light and heart rate during sleep. Four cardiac outcomes are estimated per 1 SD of habitual light standardized on all homes (the Results use the SD across bedroom-sensor homes, so bedroom estimates there are slightly smaller): (a) lowest sleeping heart rate (beats/min), (b) heart-rate spread during sleep (beats/min), (c) dipping (sleeping ÷ daytime heart rate, where a higher value indicates less dipping and 0.01 equals 1 percentage point less dipping), and (d) stress score during sleep (points on a 0–100 scale). Estimates are shown separately for homes with a bedroom sensor and homes with a sensor in another room (negative control), and for habitual daytime indoor light (specificity check, shown with open markers). Models were adjusted for age, BMI, diabetes group, site, and season, not HbA1c. Text above each panel gives the bedroom minus other-room difference (95% CI, not corrected across the four outcomes) from a pooled model with an exposure × room interaction, in which covariate effects were shared by both room groups. It can therefore differ slightly from the difference between the two estimates shown. Circles are point estimates, horizontal lines 95% confidence intervals, and n the number of adults in each analysis. Blue: 95% CI excludes 0. Grey: 95% CI includes 0.

## Discussion

In 1,743 adults across the type 2 diabetes spectrum, treated diabetes combined later evenings, more broken sleep, and more light during sleep with a higher nocturnal heart rate and weaker heart-rate dipping. In exploratory analyses, heart rate was higher in lit than in nearby dark sleep minutes, more with bedroom sensors, including in medication-treated type 2 diabetes, whereas across nights heart rate in the first 5 h of sleep rose similarly with light in both locations. More habitual light during sleep was associated with a higher lowest sleeping heart rate and weaker dipping after adjustment for HbA1c. In separate models without HbA1c adjustment, dipping was similarly associated with light in other rooms. Glucose, the primary outcome, was slightly higher with more light during sleep, similarly with bedroom and other-room sensors. Thus, the within-night difference in heart rate, but not the association with glucose, was larger with bedroom sensors.

### Light at night and the sleeping heart

Heart rate is influenced by sympathetic activity [23], which falls in non-REM sleep and rises in REM sleep and with arousal [36]. Comparisons within a night account for factors shared across that night, but not for those that change within it, such as waking, sleep stage, and time since sleep onset, which may also determine when a light comes on. The bedroom excess in lit minutes remained in still mid-sleep minutes, where heart rate was also higher with light on elsewhere, whereas across nights heart rate in the first 5 h of sleep rose similarly with light in both locations. On nights with dark minutes before and after the lit minutes, the bedroom excess was smaller and imprecise: heart rate in lit minutes exceeded that in the preceding dark minutes similarly in both locations, and the excess appeared only relative to the dark minutes afterward. The excess was also present in lit minutes more than 10 min after the last observed dark minute, including still mid-sleep minutes, although these came from partly different nights than the earlier lit minutes, and in all minutes asleep it partly reflected a negative lit–dark difference with other-room sensors (Supplementary Table S6). Sleep stage, posture, and brief arousals can change within 30 min, and the difference did not increase with brightness (Supplementary Information). The larger rise at light-on (Fig. 3) concerns the moment a light came on, when the sleeper may also have woken or gotten up. Its bedroom excess was small and imprecise when the tracker showed the sleeper still and asleep. Wrist trackers cannot detect eye opening and miss brief arousals [37], and here the tracker recorded an awakening near fewer light-ons than expected by chance, which could reflect missed awakenings, offsets between the device clocks, or lights switched on by others, so light and arousal could not be separated. The other-room control addresses household routines but not the sleeper’s own waking, because a sleeper who wakes but stays in bed lights the bedroom, with a lamp, phone, or television, not other rooms. Light itself, waking around light use, or both may explain the bedroom excess.

Weaker dipping, a higher lowest sleeping heart rate, and a higher stress score, which reflects lower heart-rate variability [34], could likewise reflect less withdrawal of sympathetic tone, or less vagal activity, at night. All three were associated with more habitual light during sleep after adjustment for HbA1c together with tracker-recorded wakefulness or, in a subset, with daily steps, oxygen desaturation during sleep, and depression score, though not for medication, sex, or diagnosed sleep apnea. The stress-score association, however, attenuated to near zero after adjustment for the lowest sleeping heart rate. Light could act on this pathway: it affects human heart rate, possibly through the circadian pacemaker [38]. In the laboratory, light during sleep raised heart rate and lowered heart-rate variability, changes attributed to sympathetic activation [5]. Indoor light during sleep has also been linked to lower heart-rate variability in young adults [39], and bedroom light at night to higher night-time blood pressure in older adults [9]. Heart rate, dipping, and the stress score are not specific to sympathetic activity, and without measures of sympathetic nerve activity, sympathetic activation by light remains a hypothesis.

Why brighter nights predict death, especially from cardiometabolic causes [12], is not known. Higher nocturnal heart rate [16] and blunted heart-rate dipping [17, 18] themselves predict cardiovascular events and death. If light during sleep sustains sympathetic tone, the higher lowest sleeping heart rate and weaker dipping seen here would be a plausible path from light at night to that mortality and to the cardiovascular outcomes seen in population studies [10, 11, 13]. Weaker dipping, and part of the higher lowest heart rate, were also seen with light elsewhere in the home. Thus, they may also reflect household routines, brief arousals the tracker misses, or conditions that raise sympathetic tone and bring lights on at night, such as sleep apnea [40], cardiac autonomic neuropathy, or cardiovascular disease.

### Diabetes, light, and the sleeping heart

Insulin-treated participants had the largest share of the sleep period with bedroom light, a 7.7 beats/min higher lowest sleeping heart rate, and 5.45 percentage points less heart-rate dipping than participants without diabetes, and those treated with oral or non-insulin medication were intermediate (Table 2). In type 2 diabetes, a higher resting heart rate [14] and cardiac autonomic dysfunction [15] predict death, so the groups with the most light during sleep also had the heart-rate profile linked to higher risk. How much light contributes to these differences is unresolved: the within-night comparison concerns minutes with the light on rather than a person’s lowest sleeping heart rate or dipping, and medication and cardiac autonomic neuropathy may also contribute. Liraglutide, a glucagon-like peptide-1 receptor agonist, was shown to raise night-time heart rate by 6.3 beats/min against placebo [41]. Two findings suggest that the link between light and the sleeping heart is not simply a marker of poorer glycemic control. Each within-night comparison holds a person’s long-term glycemic control, medication, and diabetes duration constant. The difference in heart rate was present in the medication-treated groups, although it was imprecise in still mid-sleep minutes, as was its difference from that in other adults. Between people, the habitual light associations were similar after adjustment for HbA1c and pointed in the same direction with and without diabetes medication, with imprecise differences by treatment status (Supplementary Information). Adults treated for type 2 diabetes spent more of the sleep period with bedroom light, an exposure that could be changed. Whether reducing it lowers nocturnal heart rate or sympathetic tone, and with them cardiovascular risk, is untested.

### Light at night and glucose

Between people, light at night was associated with treated diabetes, as in population studies [6–8], and adjustment for HbA1c and vision attenuated the insulin-treated excess of light during sleep and later lights-off (Supplementary Fig. S2). Later lights-off was associated with higher HbA1c, partly paralleling the link between later chronotype and poorer glycemic control [42], but sleep onset was not, which could reflect household routines rather than the participant’s own sleep timing. Diabetes itself could bring light into the night, through nocturia [43], nocturnal hypoglycemia [44] (although lows rarely preceded light-on), neuropathic pain, or a light kept on for safety. Light during sleep was about 2.9-fold brighter in relative sensor units with insulin treatment, but these units are not calibrated to illuminance and cannot identify the light source. Treated participants also slept less, mainly through more time awake after sleep onset, in line with the high prevalence of sleep disorders in type 2 diabetes [45].

Unlike the within-night difference in heart rate, the small within-participant association between light during sleep and glucose was similar with sensors in other rooms [27]. However, the room difference was imprecise, and glucose around bedroom light-on showed no clear difference from the same participants’ dark nights (Supplementary Fig. S1). Thus, the room comparison did not isolate a direct effect of light, although a small effect cannot be excluded. A late meal, alcohol, illness, or a household member up late could raise both household light and glucose. Population associations, including less time in range with more blue light during sleep in type 1 diabetes [46], may partly reflect such confounding. This does not contradict the laboratory study [5], which found higher next-morning insulin resistance but similar glucose: our CGM measured glucose, not insulin sensitivity. Nor could a 10-day design capture cumulative or circadian effects [6, 8, 24–26]: without melatonin or phase measures, the later lights-off with insulin treatment could reflect later circadian timing.

### Strengths and limitations

Strengths include intra-individual comparisons across about 10 nights; concurrent home recording of light, sleep, heart rate, and glucose; a negative control; recruitment designed to balance sex, race, and ethnicity across four groups; and independent reproduction of selected main models (Supplementary Information). However, each home had one sensor, placed by the participant in a room of their choice, that measured light in that room, not at the eye. Homes with bedroom and other-room sensors differed by site (San Diego 40.6% vs 22.5% of participants and Seattle 25.6% vs 41.6%, Supplementary Table S4) and may differ in other ways. Within-night comparisons account for stable differences in baseline heart rate, but the room contrast still compares different groups of homes. Adjustment for site and measured participant characteristics did not materially alter the bedroom excess (Results), and the excess was present both in medication-treated type 2 diabetes and in the other two groups combined. These checks do not address arousal or sleep-stage changes around light exposure, or other unmeasured differences between the homes. Bedroom light was not measured in homes whose sensor was elsewhere. Light there may track it (a sleeper who gets up may light several rooms) or reach the bedroom through an open door, which would bias the negative control toward similar associations. The sensors recorded relative intensity without calibrated spectral or melanopic weighting, and we could not tell who or what switched a light on. Partners and pets may also wake the sleeper. CGM accuracy is lower in the hypoglycemic range, and lying on the sensor can cause false lows [47, 48]. Meals and alcohol were not recorded. Medications, including drugs that change heart rate such as beta-blockers and glucagon-like peptide-1 receptor agonists [41], and sex, race, and ethnicity could not be adjusted for, so associations between people, such as lights-off with HbA1c and the cardiac gradient in Table 2, may be confounded. Disease severity may also contribute to that gradient. The mechanism tests were exploratory, and the confounder, cardiovascular, wake-time, no-step, treatment-group, timing, and site analyses were specified after the main results. The stress score is a proprietary index that is not independent of heart rate, and the dipping ratio also depends on daytime heart rate.

## Conclusions

Across the type 2 diabetes spectrum, treated diabetes combined more light during sleep with a higher nocturnal heart rate and weaker heart-rate dipping, a heart-rate profile linked to cardiovascular risk. In exploratory analyses, the lit–dark difference in heart rate during sleep was larger with bedroom than with other-room sensors, including in medication-treated type 2 diabetes, but smaller and imprecise on nights with dark minutes before and after the lit period. More habitual light during sleep was associated with a higher lowest sleeping heart rate and weaker heart-rate dipping after adjustment for HbA1c. In separate models without HbA1c adjustment, dipping was similarly associated with light in other rooms. The small association between light during sleep and glucose, the primary outcome, was similar with bedroom and other-room sensors, so the room comparison did not isolate a direct effect of light on glucose. Light itself, waking around light use, or both may explain the bedroom excess. If light contributes, increased sympathetic tone is one candidate mechanism, which we did not measure directly. Trials that reduce bedroom light in people with type 2 diabetes, with light measured at the eye, could test whether this lowers nocturnal heart rate and sympathetic tone and improves glycemia.

## Data availability

The AI-READI dataset (version 3.0.0) is available to approved researchers through FAIRhub (https://doi.org/10.60775/fairhub.3) under the AI-READI data use license [28]. To protect participant privacy, the license does not allow the authors to share participant-level or derived data.

## Code availability

The custom Python code used to derive the light, sleep, heart-rate, and glucose measures from the AI-READI files and to fit all models is available from the corresponding author on request, including to editors and reviewers during peer review. Running it requires approved access to AI-READI data under the AI-READI data use license.

## Acknowledgements

We thank the AI-READI participants and study team. The AI-READI project is supported by the National Institutes of Health Common Fund Bridge2AI program (OT2OD032644).

## Funding

### Grant Support

By an unrestricted departmental funding grant from Research to Prevent Blindness (New York, New York) and by the Malcolm M. Marquis MD Endowed Fund for Innovation. The funding sources had no role in the design or conduct of the work; collection, analysis, or interpretation of the information; preparation, review, or approval of the manuscript; or decision to submit the manuscript for publication.

Research reported in this publication was supported by the National Heart, Lung, and Blood Institute of the National Institutes of Health under award number R35HL155681 (S.A.S.). The content is solely the responsibility of the authors and does not necessarily represent the official views of the National Institutes of Health.

## Author contributions

W.P. and C.M. analyzed the data and drafted the manuscript. D.-W.P. conceived the study, supervised the analysis, and revised the manuscript. S.A.S. contributed to the interpretation of the data and revised the manuscript critically for important intellectual content. All authors read and approved the final manuscript. D.-W.P. is the guarantor of this work and, as such, had full access to all the data in the study and takes responsibility for the integrity of the data and the accuracy of the data analysis.

## Additional information

### Competing interests

The authors declare no competing interests.

## Notes

### Competing Interest Statement

The authors have declared no competing interest.

### Author Declarations

AI-READI was approved by the University of Washington Institutional Review Board (STUDY00016228), with reliance agreements with the institutional review boards of the University of Alabama at Birmingham and the University of California, San Diego, and written informed consent was obtained from all participants. The Oregon Health & Science University Institutional Review Board determined that this secondary analysis of de-identified data is not human subjects research (STUDY00030782). All methods were performed in accordance with relevant guidelines and regulations and with the AI-READI data use license.

