## Supplement for "Light during sleep, nocturnal heart rate, and glucose across the type 2 diabetes spectrum: within-person and negative-control analyses of AI-READI"

Supplementary methods and results, Supplementary Tables S1–S11, Supplementary Figs. S1–S2, and the STROBE checklist are in this file. Table 1, Table 2, Figs. 1–4, and the Methods refer to the main article.

#### Supplementary methods

*Light sensor:* The ams AS7341 sensor has eight visible bands (415-680 nm), a clear channel, a 910-nm near-infrared channel, and a flicker-detection channel (the flicker-detection channel was not used). Sensor location came from the sensor_location field of the dataset. Each reading records whether the device’s own display was on. These readings were excluded, because in a dark room the display raised readings in 10 of 146 devices that could be tested. We compared integer units of the stored values, so a reading exactly at the threshold was classified as dark. Each visible channel’s quantization step was the smallest difference between distinct stored values of that channel in the participant’s file, so the lit threshold (three times the summed steps) was set per file in the sensor’s relative units.

*Coverage:* To ensure that light during sleep was fully observed, a period counted only if the light sensor recorded at least 80% of its expected readings. The light sensor recorded every 5 s, so the expected number of readings depended on the length of the period (i.e. 3,600 for a 5 h period and 5,040 for a 7 h period). Periods with <80% of the expected readings were set to missing for lit share, brightness, and lit minutes, and excluded from the analyses that used that period. Missing time was not counted as dark. We applied the same rule to the evening period as well.

*Data integrity checks:* Before any glucose analysis, we ran two checks to ensure reliability of the data. First, we looked for truncation of sleep at a clock time preset on the watch. If the watch had cut sleep off at a fixed time, many onset and wake times would fall on the same clock minute. We found no such pile-up at any fixed clock minute. Second, we compared the clocks of the sleep tracker and the light sensor. We measured the interval between evening lights-off and sleep onset. Sleep onset followed lights-off by a median of 36 min (28 min when the sensor was in the bedroom), which is what we would expect when the device clocks are aligned. All timestamps were read as coordinated universal time and converted to local time with each site’s time zone, so daylight-saving changes were handled by the conversion. This check would not detect clock offsets of up to about 30 min.

*Mechanism tests:* The four exploratory tests were (a) glucose from 60 min before to 60 min after the first light-on (occurring ≥60 min after sleep onset), compared with the same person's dark nights at the same time since sleep onset, (b) coincidence of light-on events with Garmin awake records within 10 min, compared with 20 random times per night drawn between 60 min and 5 h after sleep onset, the window in which light-on events were eligible, (c) the intra-individual model adjusted for Garmin awake minutes, and (d) glucose lows during 60 min before light-on compared with matched periods on dark nights, and the night-level association between a low and a light-on. For (a), glucose at each 5-min point was the reading nearest that time within 3 min, without interpolation, and points without such a reading were left out.

*Heart rate:* Garmin heart rate (averaged per minute) in the first 5 h of sleep and across the whole sleep period (nights with at least 60% of minutes recorded) was related to light during sleep intra-individually, with bedroom and other-room sensors analyzed separately, as for glucose.

*Daytime light:* Indoor light from 10:00 to 16:00 that day served as a specificity contrast, expected to show no association with that night's sleep onset, glucose, or heart rate. *Day length:* the group differences in lights-off and sleep onset were refitted with photoperiod and daytime light as covariates.

*Confounders and pathways:* The insulin-treated differences in light during sleep, lights-off, and sleep onset were refitted after adding candidate confounders (BMI, daily steps, the share of sleep with oxygen saturation below 90%, and the 10-item Center for Epidemiologic Studies Depression Scale (CES-D-10) score) and candidate disease-to-light pathways (HbA1c, photopic and mesopic visual acuity, and contrast sensitivity of the better eye) separately. Each pair of models was fitted in the same participants. The oxygen measure comes from the tracker’s wrist oximetry, which is not validated for this use (median 24.5% to 27.5% of sleep below 90%, Table S4), so adjustment for it does not account for sleep apnea. The sleep-onset models used each person’s median over all main sleep episodes rather than requiring the 3 episodes used for Table 2, so they include more adults (up to 1,561 in Fig. S2 vs 1,512 in Table 2).

*Cardiovascular markers:* Intra-individually, we related nightly cardiovascular markers to light during sleep and lights-off. The markers were the lowest sleeping heart rate (5th percentile), its standard deviation, dipping (mean sleeping heart rate divided by that day's 10:00 to 20:00 mean), the Garmin stress score (derived from heart-rate variability), and breathing rate during sleep. Inter-individually, we related habitual light at night to the same markers and to clinic blood pressure and pulse, N-terminal pro-B-type natriuretic peptide (NT-proBNP), troponin T, and lipids, adjusted for age, site, season, diabetes group, and BMI, and in a second model for the night markers, also HbA1c. To test whether broken sleep explained the associations, we added usual wake after sleep onset (time scored awake within the Garmin sleep period) to the HbA1c-adjusted models. We applied Benjamini–Hochberg correction [S1] within each model: across the 39 exposure–outcome pairs of the main model (three exposures against five night-time markers and eight clinic measures) and across the 15 pairs of the HbA1c-adjusted model (Table S7).

*Minute-level analyses:* Each clock minute of the sleep period was classified from its 12 expected light readings (one every 5 s). A reading was valid if all visible channels were recorded, the device’s display was off, and the sun was more than 6° below the horizon, and it was lit if it exceeded the lit threshold (Methods). A minute with at least 6 valid readings counted as light on when more than half of its valid readings were lit and as light off (dark) otherwise, so a minute with exactly half of its valid readings lit counted as dark. Minutes with fewer than 6 valid readings were left unclassified and not used. We used only minutes scored asleep (more than 5 min from any recorded awakening), without steps, and with a valid heart rate. Within each night, heart rate in light-on minutes was compared with heart rate in light-off minutes lying no more than 30 min before or after any light-on minute (the light-off minutes were pooled, not matched to individual light-on minutes). A night contributed if it had at least 3 light-on and at least 10 such light-off minutes. Each night’s difference was the mean heart rate in its light-on minutes minus the mean in its light-off comparison minutes, so minutes were averaged within nights and each night counted once, however many minutes it had. The mean difference across nights was estimated by linear regression on a constant, and the bedroom minus other-room contrast by linear regression on a bedroom indicator in the nights of both room groups. Standard errors were clustered by participant, allowing for several nights per person. The comparison was repeated in mid-sleep minutes (at least 60 min from sleep onset and from the end of the sleep period) and in mid-sleep minutes when the sleeper was still by tracker criteria (no steps, scored asleep, and a valid stress value). In still mid-sleep minutes, each night’s difference was also regressed on that night’s brightness during sleep (log10 scale). The room contrast was also estimated separately in adults with medication-treated type 2 diabetes (oral or non-insulin injectable medication, or insulin) and in the other two groups combined (no diabetes, prediabetes or lifestyle-controlled type 2 diabetes), and the difference between them was tested with a room × treatment interaction, with the same clustering. The stress-score comparison (Supplementary results) used the same rule, with at least 2 light-on and 5 light-off minutes per night.

*Bedroom and other-room sensors comparison:* A light-on event was recorded if at least 3 lit minutes were observed occurring after at least 10 minutes of observed dark. The sleeper had to be scored asleep without steps for at least half of the 10 minutes before and of the first 10 minutes after light-on. The heart rate was compared across three periods around each light-on: a baseline 10 to 5 min before, the 5 min just before, and the first 10 min after light-on. Each period needed valid heart rate in at least 3 of 5, 3 of 5, and 6 of 10 minutes, respectively (Fig. 3). Movement was taken only from recorded steps. Garmin stress values of −1 and −2, which the AI-READI documentation does not define, were treated as unknown, not as movement or stillness. Unofficial third-party descriptions of Garmin’s export define −2 as large motion, so the uncertain group may include movement in bed without steps. We grouped events by movement in the 10 min before and after light-on as steps, still by tracker criteria (no steps, and ≥80% of minutes scored asleep with a valid stress value), or uncertain, and refitted the comparison with step events left out. Standard errors were clustered by participant, allowing for repeated events in the same person. The inter-individual association of lights-off with HbA1c was refitted with usual sleep onset and sleep duration added, in the same participants. As a person-level negative control, we refitted the habitual associations separately in homes with bedroom and with other-room sensors, with the exposure standardized on the pooled sample (Fig. 4). The bedroom minus other-room difference came from a single model of both room groups with an exposure × room interaction, the base covariates (age, BMI, diabetes group, site, and season, but not HbA1c), and robust (HC3) standard errors. Because covariate effects were shared by both room groups in that model, the difference need not equal the difference between the separate estimates (for the stress score, 2.37 points rather than 2.85 − 0.71 = 2.14). These comparisons were exploratory, and their CIs were not corrected across the four cardiac outcomes. The treatment-subgroup habitual models were restricted to bedroom-sensor homes and fitted separately within medication-treated type 2 diabetes and within the other two groups combined (no diabetes, prediabetes or lifestyle-controlled type 2 diabetes), with the covariates of the main habitual models and with light during sleep standardized by one common SD across all bedroom-sensor homes in each model, so that the subgroup estimates share a scale. Their difference was the exposure × treatment (medication-treated vs not) interaction in a single model of all these homes with the same covariates, including diabetes group, and robust (HC3) standard errors. Because covariate effects were shared across groups in that model, the difference need not equal the difference between the subgroup estimates. Night-time cardiac markers by diabetes group (Table 2) used the Table 2 model. As a specificity check, we related habitual daytime indoor light (10:00 to 16:00) to the same outcomes. A further check related HbA1c to daytime light, evening brightness, and the contrast between them, alone and together with lights-off.

*Heart-rate variability:* AI-READI contains no beat-to-beat intervals, so standard variability measures could not be computed. The same minute-level comparisons were repeated with the Garmin stress score (0 to 100, recorded each minute), which Garmin derives from heart-rate variability while the wearer is inactive. Higher scores indicate lower variability (Garmin’s bands: 0–25 rest, 26–50 low, 51–75 medium, and 76–100 high stress).

We used Python 3.14.7 (NumPy 2.5.3, pandas 2.3.3, statsmodels 0.15.0) for analyses and independently reproduced selected main tables and models in R (data.table, sandwich, lmtest). Claude (Anthropic) was used to help write the Python analysis code, which also drew the figures. All estimates agreed closely (bedroom excess in heart rate at light-on: 3.07 vs. 3.14 beats/min, and lowest sleeping heart rate per SD of light during sleep: 1.38 in both). The small differences traced to minor differences between the two downloads of the same release, which gave slightly different numbers of usable nights and events (for example, 145 and 187 rather than 147 and 189 light-on events with heart rate). With these versions, the analysis code (version of 4 October 2026) reproduced every manuscript estimate it was checked against. Reporting follows STROBE [S2]. The checklist is at the end of this file.

#### Supplementary Table S1. Keyword rules used to group sensor locations

| **Group** | **Matched text includes** |
| --- | --- |
| Bedroom | “bed”, “sleep”, “nursery” |
| Living area | living, family, den, lounge, TV, great room, sitting, front room, parlor |
| Kitchen or dining | kitchen, dining, breakfast |
| Office | office, study, desk, computer |
| Other | anything else |

#### Supplementary Table S2. Glucose around light-on during sleep, and coincidence of light-on with recorded awakenings

|  | **Bedroom sensor** | **Other-room sensor** |
| --- | --- | --- |
| Light-on events meeting the light-coverage rule (participants) | 295 (163) | 337 (196) |
| Events analyzed in the glucose comparison (participants) | 211 (130) | 240 (163) |
| Glucose vs own nights without light, mmol/l (95% CI) |  |  |
| 60–35 min before light-on | 0.03 (−0.21 to 0.27) | −0.02 (−0.24 to 0.19) |
| 30–5 min before | 0.02 (−0.20 to 0.23) | 0.00 (−0.22 to 0.22) |
| 5–30 min after | −0.16 (−0.34 to 0.02) | −0.01 (−0.25 to 0.24) |
| 35–60 min after | 0.07 (−0.13 to 0.27) | 0.21 (−0.02 to 0.44) |
| Light-on within 10 min of a recorded awakening: observed vs chance (events) | 35.9% vs 42.5% (295) | 37.7% vs 41.5% (337) |

#### Supplementary Table S3. Participants, nights, and events in each analysis

| **Analysis (where reported)** | **Participants, nights, or events** |
| --- | --- |
| Homes with light-sensor data (Results) | 2231 homes |
| Analysis cohort: at least five eligible evenings (Table 1) | 1743 participants, one per home (bedroom 722, living room 809, kitchen or dining 83, office 92, other 37) |
| Garmin main sleep episodes, all participants with tracker data (Results) | 19249 episodes in 2095 people |
| Cohort with at least 1 main sleep episode | 1612 people |
| Nights with CGM data and eligible evening light (Results) | 13129 nights in 1713 people |
| Cohort with glucose in the first 5 h after sleep onset | 9907 nights in 1475 people |
| Lights-off by group (Table 2) | 1658 people |
| Sleep timing by group, at least 3 main sleep episodes (Table 2) | 1512 people |
| Light during sleep by group, bedroom sensors, at least 3 nights (Table 2, Table S5) | 582 people |
| Light during sleep, other-room sensors, at least 3 nights | 883 people |
| Cohort with at least 3 nights of night-time heart-rate markers | 1473 people |
| Night-time heart-rate markers by group (Table 2) | 1425 to 1467 people |
| Table 2 heart-rate rows with BMI and other covariates (Table S10) | 1135 to 1171 people |
| Between-person cardiovascular models (Table S7): light during sleep, bedroom sensors | 539 to 580 people (522 to 540 with HbA1c) |
| Between-person cardiovascular models (Table S7): lights-off | 1356 to 1652 people (1318 to 1356 with HbA1c) |
| Between-person cardiovascular models (Table S7): lit minutes after dusk | 1422 to 1737 people (1384 to 1425 with HbA1c) |
| Pooled bedroom and other-room sample of Fig. 4 (lowest sleeping heart rate) | 1381 people |
| Habitual heart-rate markers with steps, desaturation, and depression score (Table S9) | 395 people (stress score 409); with HbA1c 384 (398) |
| Stress score adjusted for the lowest sleeping heart rate (Table S9) | 537 people (520 with HbA1c) |
| Light during sleep and glucose, within participants (Fig. 2) | Bedroom 511 people, 3605 nights; other rooms 806 people, 5890 nights |
| Lights-off and glucose on the same nights (Fig. 2) | 8185 nights |
| Light-on events at least 60 min after sleep onset (Results) | 632 events (295 bedroom, 337 other-room) |
| Glucose around light-on (Fig. S1, Table S2) | 451 events in 293 participants (bedroom 130, other rooms 163) |
| Light-on events and glucose lows (Supplementary results) | 622 events |
| Light during sleep and night-level heart rate (Supplementary results) | 4939 nights |
| Heart rate in lit vs nearby dark minutes of sleep (Results, Table S11) | Bedroom 289 adults, 675 nights; other rooms 448 adults, 1058 nights |
| Mid-sleep minutes, still by tracker criteria (Supplementary results) | Bedroom 170 adults, 340 nights; other rooms 275 adults, 519 nights |
| Timing checks: nights with dark minutes before and after the lit minutes (Table S6) | Bedroom 150 adults, 273 nights; other rooms 187 adults, 305 nights |
| Heart rate at light-on (Fig. 3) | Bedroom 147 events in 95 adults; other rooms 189 events in 135 adults |
| Heart rate at light-on by movement (Fig. 3c) | Bedroom: steps 51, uncertain 51, still 45; other rooms: steps 48, uncertain 49, still 92 |
| Stress score at light-on (Supplementary results) | Bedroom 204 events in 105 adults; other rooms 329 events in 175 adults |
| Stress score at light-on, still by tracker criteria (Supplementary results) | Bedroom 123 events in 60 adults; other rooms 234 events in 124 adults |

Counts as reported in the main text and Supplementary results, plus cohort steps and the samples of Tables S5–S11 from the same analysis code. Light-on events were defined differently for glucose (first lit period of at least 2 min, at least 60 min after sleep onset) and for heart rate (at least 3 lit minutes after 10 observed dark minutes, with the sleeper scored asleep without steps around the event). See Supplementary methods.

#### Supplementary results: nocturnal glucose lows

Nocturnal glucose lows in the first 5 h after sleep onset were uncommon: 4.3% of nights with insulin, 2.9% with oral or non-insulin treatment, and 2.6% in the other two groups combined (no diabetes, prediabetes or lifestyle-controlled type 2 diabetes; level 2: 1.1–1.3%). Lows were not more frequent before light-on than at matched times on dark nights in any diabetes or room group, and nights with a low were not more likely to have a light-on (risk differences −1.1 to +3.0 percentage points, 95% CIs including zero). Only 5 of the 622 light-on events in participants with CGM data followed a low. In these, glucose was 3.4 mmol/l at light-on and 5.3 mmol/l 60 min later. Of 647 light-on events on nights with light and sleep data, 632 met the light-coverage rule (295 bedroom, 337 other-room). The lows analysis used the 622 in participants with CGM data, and the glucose comparison around light-on (Fig. S1, Table S2) further required CGM readings around the event and at least 2 of the participant’s nights without light, leaving 211 of 224 bedroom events in 130 participants and 240 of 266 other-room events in 163 (210 or 211 and 239 or 240 events in each period).

#### Supplementary results: additional analyses

*Evening light:* We estimated the share of night-to-night variance that lay between homes (intraclass correlation). Most of the night-to-night variance in evening brightness and lit minutes lay between homes (intraclass correlation 0.67 and 0.70).

*Sleep timing and glucose:* Total sleep showed small associations: longer nights were associated with slightly higher glucose in the first 5 h after sleep onset (+0.031 mmol/l per hour, 0.013 to 0.048) and slightly lower glucose from 00:00 to 06:00 (−0.019, −0.034 to −0.0039). Later sleep onset was associated with lower glucose in early sleep (−0.10 mmol/l per hour, −0.12 to −0.080). Light across the whole sleep period was not associated with glucose in the 4 h after waking in either group (bedroom: 0.0033 mmol/l per 10 percentage points, −0.034 to 0.041).

*Light during sleep and glucose, room contrasts, and sensitivity analyses:* Per 10-fold increase in brightness in the first 5 h of sleep, glucose was 0.079 mmol/l higher (0.019 to 0.138) with bedroom sensors and 0.078 (0.043 to 0.113) with other-room sensors (difference 0.001, −0.069 to 0.070). On nights with a sleep period of at least 5 h, the estimates per 10 percentage points lit were 0.032 with bedroom sensors (−0.006 to 0.069, 479 people, 3,213 nights) and 0.032 with other-room sensors (0.014 to 0.050, 764 people, 5,380 nights), a difference of 0.000 (−0.042 to 0.042), and per 10-fold brightness 0.074 (0.009 to 0.138) and 0.076 (0.038 to 0.113), a difference of −0.002 (−0.077 to 0.073). For glucose in the 4 h after waking, the bedroom minus other-room differences were −0.001 (−0.041 to 0.039) for the lit share of the whole sleep period and 0.017 (−0.033 to 0.067) for its brightness. Later lights-off was associated with glucose from 00:00 to 06:00 but not in the first 5 h after sleep onset on the same nights (0.028, 0.009 to 0.047, vs −0.016, −0.038 to 0.005 in 1,169 people and 8,185 nights) and on those with a sleep period of at least 5 h (0.028, 0.008 to 0.049, vs −0.012, −0.035 to 0.012 in 1,097 people and 7,427 nights). In a sensitivity analysis, adjustment for same-evening glucose (18:00–24:00), a period that overlaps the start of the first 5 h after sleep onset when sleep begins before midnight (median sleep onset 23:06), changed the lights-off estimates from 0.026 to 0.031 mmol/l per hour (0.016 to 0.046) for 00:00 to 06:00 and from −0.019 to −0.008 (−0.026 to 0.009) for the first 5 h after sleep onset, in the nights with evening glucose. Lit minutes after dusk remained unassociated with glucose (−0.007, −0.031 to 0.018, and −0.018, −0.047 to 0.012, per 60 min).

*HbA1c and other glycemic measures:* Across people with a bedroom sensor, light during sleep was not associated with HbA1c (0.3 mmol/mol per 10 percentage points, −0.2 to 0.8), visit glucose (0.083 mmol/l, −0.067 to 0.23), or mean glucose during sleep (0.089 mmol/l, −0.028 to 0.21). In an exploratory analysis, the association between later lights-off and higher HbA1c persisted after adjustment for usual sleep onset (0.089 SD per SD, 0.035 to 0.142) and sleep duration (0.086, 0.033 to 0.139), and a longer interval between lights-off and falling asleep went with lower HbA1c (−0.079, −0.138 to −0.020). Sleep onset showed no correlation with HbA1c (−0.021, −0.082 to 0.040). The association was similar in homes with other-room and bedroom sensors (0.085 vs 0.051 SD per SD of the pooled sample, difference −0.05, −0.13 to 0.03, from one model with an exposure × room interaction, so it need not equal the difference of the two slopes), and this did not change when daytime indoor light or the contrast between daytime and evening light was added to the model (0.068 in both models). Evening brightness showed no correlation with HbA1c (0.003, −0.032 to 0.038).

*Treatment gradient:* Adding BMI, daily steps, oxygen desaturation during sleep, and depression score attenuated the insulin-treated excess of light during sleep from 16.3 to 14.4 percentage points. Adding HbA1c and the vision measures attenuated it from 15.1 to 10.3 percentage points and the later lights-off from 23.6 to 5.4 min (Fig. S2). Vision contributed little beyond HbA1c. Kidney function and nocturia could not be assessed.

*Heart rate during sleep:* Sleeping heart rate was available for 4,939 nights. Light in the first 5 h of sleep was associated with a small rise in heart rate, in both bedroom and other-room sensors (+0.19 [0.04 to 0.33] and +0.21 [0.07 to 0.34] beats/min per 10 percentage points, difference −0.02, −0.22 to 0.18), and per 10-fold increase in brightness (+0.47 and +0.66, difference −0.19, −0.67 to 0.29). Across the whole sleep period, the association appeared with bedroom sensors (+0.18, 0.04 to 0.32) but not with other-room sensors (+0.04, −0.07 to 0.14), although the difference was imprecise (0.14, −0.04 to 0.32). Nights with light during sleep were slightly longer, in both bedroom and other-room sensors (+3.7 min [1.0 to 6.3] and +4.3 min [2.5 to 6.0] of Garmin sleep per 10 percentage points).

*Daytime light and day length:* On a given day, indoor daylight was not associated with sleep onset (+1.4 min per 10-fold increase, −5.7 to 8.6), early-sleep glucose (−0.019 mmol/l, −0.082 to 0.044), or sleeping heart rate (−0.21 beats/min, −0.69 to 0.27). Further adjustment for photoperiod and daytime light showed little change among insulin-treated participants (sleep onset changed from +26.7 to +24.7 min and lights-off from +17.6 to +16.9 min). These models included 1,443 to 1,515 participants with complete data (lights-off difference before adjustment +17.6 min, 95% CI −0.7 to 35.8).

*Minute-level heart rate and stress score:* Mean heart rate with the light on minus that in light-off minutes within 30 min of any lit minute, by sensor room. In all minutes asleep without steps: bedroom 1.7 beats/min (1.1 to 2.3, 289 adults, 675 nights), other rooms 0.1 (−0.3 to 0.4, 448 adults, 1,058 nights), bedroom excess 1.6 (1.0 to 2.3). In mid-sleep minutes: bedroom 2.2 (1.5 to 2.8, 204 adults, 442 nights), other rooms 0.7 (0.2 to 1.1, 319 adults, 639 nights), bedroom excess 1.5 (0.7 to 2.3). In mid-sleep minutes when the sleeper was still by tracker criteria: bedroom 2.0 (1.4 to 2.6, 170 adults, 340 nights), other rooms 0.8 (0.4 to 1.3, 275 adults, 519 nights), bedroom excess 1.2 (0.4 to 1.9). The still mid-sleep difference did not increase with the night’s brightness during sleep (per 10-fold, bedroom +0.5 beats/min [−0.5 to 1.4, p=0.32] and other rooms −0.3 [−0.9 to 0.3]). By diabetes treatment (all minutes asleep without steps), the bedroom excess was 1.2 (0.4 to 2.1) within medication-treated type 2 diabetes (bedroom 113 adults and 291 nights, other rooms 179 adults and 462 nights) and 1.9 (1.0 to 2.9) in the other two groups combined (no diabetes, prediabetes or lifestyle-controlled type 2 diabetes, with 176 adults and 384 nights for bedroom and 269 adults and 596 nights for other rooms), a difference of −0.7 (−2.0 to 0.6, p=0.29). In still mid-sleep minutes it was 0.9 (−0.1 to 1.9, 74 and 125 adults) and 1.4 (0.3 to 2.6, 96 and 150 adults), a difference of −0.5 (−2.0 to 1.0, p=0.49). Before light-on, heart rate rose by 0.7 beats/min (0.2 to 1.2) with bedroom sensors and 0.8 (0.3 to 1.3) with other-room sensors. While asleep, the stress score was 3.3 points (2.2 to 4.3) higher with the bedroom light on than in light-off minutes within 30 min of any lit minute on the same night. A light on in other rooms made no difference (−0.1, −1.0 to 0.7). The bedroom excess was 3.4 points (2.1 to 4.7) overall and 3.8 (2.1 to 5.4) in mid-sleep minutes when the sleeper was still by tracker criteria (both p<0.001). At light-on (204 bedroom events in 105 adults and 329 other-room events in 175 adults, more than for heart rate because the coverage rule was applied to each measure’s own valid minutes), the stress score rose by 3.8 points (1.9 to 5.8) with bedroom light and 1.5 (0.5 to 2.6) with light elsewhere, a difference of 2.3 (0.05 to 4.47, p=0.045). The stress score did not rise more beforehand in bedrooms than elsewhere (difference −0.3, −1.5 to 0.9). When the sleeper was still by tracker criteria (123 bedroom events in 60 adults and 234 other-room events in 124 adults), the bedroom excess in the stress score at light-on was 1.0 points (−0.8 to 2.8). Stillness required a valid stress score, so every still event entered this analysis, whereas only 45 bedroom and 92 other-room still events also had a valid heart-rate rise (Fig. 3c).

*Cardiovascular markers:* Within medication-treated type 2 diabetes (bedroom-sensor homes), more habitual light during sleep was associated with weaker dipping (0.66 percentage points per SD, 0.01 to 1.31, 219 people), a higher lowest sleeping heart rate (1.25 beats/min, 0.10 to 2.40), and a higher stress score (2.24 points, −0.07 to 4.55, 226 people). After adjustment for HbA1c, these were 0.71 (0.06 to 1.36), 1.03 (−0.07 to 2.13), and 1.80 (−0.39 to 3.99). In the other two groups combined (no diabetes, prediabetes or lifestyle-controlled type 2 diabetes, 320 to 328 people), the estimates were 1.21 (−0.03 to 2.45), 1.69 (0.24 to 3.13), and 3.64 (−0.18 to 7.46), and the differences between the groups were small and imprecise (dipping −0.64 [−2.03 to 0.75], lowest heart rate −0.59 [−2.43 to 1.24], and stress score −1.61 [−6.06 to 2.84]). In a person-level negative control (Fig. 4), dipping was similarly associated with habitual light during sleep in homes with other-room and bedroom sensors (0.007 vs 0.008 per SD), and the lowest sleeping heart rate about half as strongly (+0.70 vs +1.47 beats/min per SD, difference 0.85, −0.19 to 1.89). The stress score (bedroom +2.85 vs other rooms +0.71 points, difference 2.37, 0.01 to 4.73) and heart-rate spread (difference 0.15 beats/min, 0.002 to 0.29) were larger with bedroom sensors. These differences come from the pooled interaction model (Supplementary methods), are not adjusted for HbA1c, and are not corrected across outcomes. Habitual daytime indoor light was associated with a slightly smaller heart-rate spread (−0.08 beats/min per SD, −0.15 to −0.004), opposite in direction to light at night (Fig. 4b). Habitual light at night was not associated with clinic blood pressure, pulse, NT-proBNP, troponin T, or lipids after correction (clinic pulse with light during sleep, +1.03 beats/min per SD, 0.05 to 2.01, q=0.13), and light during sleep was not associated with breathing rate during sleep (+0.18 breaths/min per SD, −0.02 to 0.38, q=0.18, Table S7). Later lights-off showed the same pattern as light during sleep (lowest sleeping heart rate +1.1 beats/min per SD, q<0.001). Adding usual time awake after sleep onset to the HbA1c-adjusted models barely changed the light-during-sleep associations (lowest heart rate +1.28 and +1.25 beats/min per SD without and with it, and dipping and stress score likewise). Intra-individual night-level markers showed the same shared-night pattern as seen for glucose.

#### Supplementary results: checks specified after the main results

These checks were specified after the main results and run with the same analysis code (version of 4 October 2026). Each first reproduced the manuscript estimate it started from (samples in Table S3). Homes with bedroom and other-room sensors were similar in age, BMI, HbA1c, diabetes group, season, sleep, and night-time heart rate (all other standardized differences within ±0.16), but bedroom sensors were more common in San Diego (40.6% vs 22.5%) and less common in Seattle (25.6% vs 41.6%), and other-room sensors recorded more lit minutes in the first 3 h after dusk (median 92 vs 164, standardized difference −0.72, Table S4). Among the 582 participants with bedroom sensors and at least 3 nights, the median sleep-period lit share was above zero in 38.5% of those without diabetes, 32.4% with prediabetes or lifestyle-controlled type 2 diabetes, 47.7% with oral or non-insulin medication, and 60.3% with insulin (Table S5).

Timing checks (Table S6, all minutes asleep without steps): with dark minutes taken within 15 or 60 min instead of 30, or with a straight-line drift removed, the bedroom excess was 1.61 (0.89 to 2.32), 1.44 (0.85 to 2.04), and 1.65 (0.93 to 2.38) beats/min. On the nights with dark minutes both before and after the lit minutes (150 adults with bedroom and 187 with other-room sensors), it was 0.86 (−0.31 to 2.02): lit minutes exceeded the preceding dark minutes similarly with bedroom and other-room sensors (2.96 and 2.62 beats/min, difference 0.34, −1.05 to 1.72) but exceeded the following dark minutes more with bedroom sensors (1.64 and 0.19, difference 1.45, 0.23 to 2.67). The excess was present in early lit minutes, within 10 min after the last dark minute (1.22, 0.34 to 2.10), and in sustained lit minutes (1.31, 0.64 to 1.98), when heart rate was 0.78 beats/min above that in nearby dark minutes with bedroom sensors and 0.53 beats/min below it with other-room sensors. In still mid-sleep minutes, the excess was 0.65 (−0.18 to 1.48), 1.25 (0.53 to 1.98), and 1.37 (0.53 to 2.20) with the 15-min and 60-min limits and with drift removed, 1.41 (0.54 to 2.29) in sustained and 0.47 (−0.56 to 1.50) in early lit minutes, and 0.16 (−1.09 to 1.40) on nights with dark minutes before and after the lit minutes (86 adults with bedroom and 96 with other-room sensors).

Site (Table S11): adding site to the model of the nightly lit–dark differences left the bedroom minus other-room difference at 1.63 beats/min (0.98 to 2.27), and also adding season, diabetes group, and age gave 1.52 (0.89 to 2.16), against 1.64 (0.97 to 2.31) as reported. The difference was positive in Birmingham, San Diego, and Seattle (1.40, 1.95, and 1.62 beats/min), with no evidence that it varied by site (room × site interaction p=0.82). With other-room sensors, the lit–dark difference in all minutes asleep was between −0.08 and 0.16 beats/min at every site, but 0.74 to 1.18 in still mid-sleep minutes. In mid-sleep minutes, the two adjusted differences were 1.45 (0.65 to 2.24) and 1.33 (0.54 to 2.12), and in still mid-sleep minutes 1.14 (0.36 to 1.91) and 1.09 (0.32 to 1.86). Within sites, they were positive everywhere but less precise (interaction p=0.80 and 0.61).

All between-person cardiovascular tests (Table S7): in the main model, 8 of 39 tests had q<0.05, all for night-time heart-rate markers with light during sleep or lights-off. No clinic measure did (smallest q, 0.10). With HbA1c added, 9 of 15 had q<0.05. Glycemic models (Table S8): four of the 15 passed Bonferroni correction: later lights-off with higher HbA1c and visit glucose, longer sleep with lower HbA1c, and more night-to-night variability in sleep timing with lower visit glucose.

Additional adjustment (Tables S9 and S10): in the 395 participants with daily steps, oxygen desaturation during sleep, and depression score, the association of habitual light during sleep with the lowest sleeping heart rate was 1.84 beats/min per SD as reported and 1.64 with all three added (dipping 0.92 and 1.05, and stress score 3.15 and 2.67 in 409 participants). Adjusted for the lowest sleeping heart rate, the stress-score association was 0.00 points per SD (−1.12 to 1.13, 537 participants, and 0.09 [−1.06 to 1.24] with HbA1c). In the model of Table 2, adding BMI reduced the differences from no diabetes by 16% to 27% (with insulin, lowest sleeping heart rate from 8.07 to 6.76 beats/min, dipping from 5.46 to 4.19, and stress score from 15.30 to 12.29 points, in 1,135 to 1,171 participants), and also adding daily steps, oxygen desaturation, and depression score changed them little.

#### Supplementary Table S4. Participants with bedroom and other-room sensors

| **Characteristic** | **Bedroom sensor (n=722)** | **Other room (n=1021)** | **Standardized difference** |
| --- | --- | --- | --- |
| Age, years, mean (SD) | 59.6 (11.3), n=722 | 61.4 (11.3), n=1021 | −0.16 |
| Body mass index, kg/m², mean (SD) | 30.4 (7.4), n=719 | 29.8 (7.2), n=1020 | +0.08 |
| HbA1c, %, median (IQR) | 5.8 (5.5–6.3), n=700 | 5.8 (5.5–6.4), n=998 | −0.03 |
| Daily steps, median (IQR) | 8248 (5912–11109), n=607 | 7929 (5870–10675), n=916 | +0.07 |
| Sleep with oxygen saturation <90%, %, median (IQR) | 27.5 (12.9–44.2), n=434 | 24.5 (11.9–39.4), n=761 | +0.09 |
| Depression score (CES-D-10), median (IQR) | 5 (2–9), n=722 | 5 (2–8), n=1018 | +0.12 |
| Usual lights-off, clock time, median (IQR) | 22:55 (21:56–00:07), n=697 | 22:47 (21:55–23:47), n=961 | +0.10 |
| Lit minutes in the first 3 h after dusk, median (IQR) | 92 (41–165), n=722 | 164 (97–180), n=1021 | −0.72 |
| Evening brightness, relative sensor units, median (IQR) | 0.02 (0.01–0.07), n=722 | 0.02 (0.01–0.08), n=1021 | −0.03 |
| Usual sleep onset, clock time, median (IQR) | 22:59 (22:20–00:02), n=605 | 23:11 (22:28–00:06), n=907 | −0.05 |
| Usual wake time, clock time, median (IQR) | 06:43 (06:03–07:35), n=605 | 06:56 (06:07–07:49), n=907 | −0.07 |
| Usual total sleep, h, median (IQR) | 5.9 (5.1–6.7), n=605 | 6.0 (5.2–6.8), n=907 | −0.08 |
| Usual sleep period, h, median (IQR) | 7.6 (6.8–8.3), n=605 | 7.6 (6.9–8.3), n=907 | −0.02 |
| Usual time awake after sleep onset, min, median (IQR) | 88 (53–123), n=605 | 81 (54–119), n=907 | +0.07 |
| Lowest sleeping heart rate, beats/min, median (IQR) | 61.0 (55.0–68.5), n=560 | 60.0 (55.0–66.4), n=866 | +0.11 |
| Heart-rate spread during sleep, beats/min, median (IQR) | 4.6 (4.0–5.6), n=560 | 4.6 (3.9–5.6), n=866 | +0.02 |
| Dipping ratio (sleeping/daytime heart rate), median (IQR) | 0.83 (0.79–0.88), n=560 | 0.83 (0.78–0.88), n=865 | +0.06 |
| Stress score during sleep, median (IQR) | 34.9 (18.2–54.8), n=577 | 31.3 (17.3–51.1), n=890 | +0.13 |
| Breathing rate during sleep, breaths/min, median (IQR) | 15.0 (13.9–16.4), n=578 | 14.7 (13.8–16.0), n=889 | +0.15 |
| Light during sleep in the sensor’s room, % of the sleep period, median (IQR) | 0.0 (0.0–2.3), n=582 | 0.0 (0.0–5.6), n=883 | −0.08 |
| **Diabetes group, n (%)** | | | |
| No diabetes | 240 (33.2) | 365 (35.7) |  |
| Prediabetes or lifestyle-controlled type 2 diabetes | 176 (24.4) | 249 (24.4) |  |
| Oral or non-insulin injectable medication | 227 (31.4) | 293 (28.7) |  |
| Insulin | 79 (10.9) | 114 (11.2) |  |
| **Site, n (%)** | | | |
| Birmingham | 244 (33.8) | 366 (35.8) |  |
| San Diego | 293 (40.6) | 230 (22.5) |  |
| Seattle | 185 (25.6) | 425 (41.6) |  |
| **Season, n (%)** | | | |
| Fall | 191 (26.5) | 247 (24.2) |  |
| Spring | 193 (26.7) | 291 (28.5) |  |
| Summer | 126 (17.5) | 186 (18.2) |  |
| Winter | 212 (29.4) | 297 (29.1) |  |

Included homes, one participant per home. Other rooms: living room 809, kitchen or dining 83, office 92, other 37. Continuous variables are mean (SD) or median (interquartile range), with the number of participants with data. Usual sleep and heart-rate values are each participant’s median over nights. Standardized difference = (bedroom mean − other-room mean) / pooled SD. Oxygen saturation was measured by the wrist tracker and is not clinically calibrated. HbA1c, glycated hemoglobin; CES-D-10, 10-item Center for Epidemiologic Studies Depression Scale.

#### Supplementary Table S5. Light during sleep by diabetes group, bedroom sensors

| **Group** | **Participants** | **Median sleep-period lit share >0%, n (%)** | **Median sleep-period lit share ≥10%, n (%)** | **Median sleep-period lit share ≥50%, n (%)** | **Mean % of the sleep period lit** |
| --- | --- | --- | --- | --- | --- |
| All | 582 | 245 (42.1) | 100 (17.2) | 55 (9.5) | 10.5 |
| No diabetes | 200 | 77 (38.5) | 27 (13.5) | suppressed | 6.9 |
| Prediabetes or lifestyle-controlled type 2 diabetes | 145 | 47 (32.4) | 18 (12.4) | suppressed | 5.4 |
| Oral or non-insulin injectable medication | 174 | 83 (47.7) | 37 (21.3) | 26 (14.9) | 14.6 |
| Insulin | 63 | 38 (60.3) | 18 (28.6) | 13 (20.6) | 22.4 |

Bedroom-sensor homes with at least 3 nights of light during sleep. Each participant’s lit share is the median percentage of the sleep period with the bedroom light on. The last column is its mean across participants. Counts under 11 are suppressed, and a second count in the same column is suppressed so that the first cannot be derived from the total.

#### Supplementary Table S6. Timing checks of the within-night heart-rate difference

| **Comparison** | **Bedroom sensor** | **Other room** | **Bedroom minus other room** | **p** | **Adults (bedroom / other)** | **Nights (bedroom / other)** |
| --- | --- | --- | --- | --- | --- | --- |
| **All minutes asleep without steps** | | | | | | |
| As reported: dark minutes within 30 min | 1.70 (1.14 to 2.27) | 0.06 (−0.30 to 0.43) | 1.64 (0.97 to 2.31) | <0.001 | 289/448 | 675/1058 |
| Dark minutes within 15 min | 1.37 (0.81 to 1.92) | −0.24 (−0.69 to 0.22) | 1.61 (0.89 to 2.32) | <0.001 | 231/334 | 497/615 |
| Dark minutes within 60 min | 1.92 (1.42 to 2.42) | 0.48 (0.16 to 0.80) | 1.44 (0.85 to 2.04) | <0.001 | 343/518 | 895/1403 |
| Straight-line drift removed (30 min) | 1.66 (1.06 to 2.27) | 0.01 (−0.38 to 0.41) | 1.65 (0.93 to 2.38) | <0.001 | 289/448 | 675/1058 |
| Nights with dark minutes before and after: lit minus all nearby dark minutes | 2.49 (1.52 to 3.47) | 1.63 (1.00 to 2.27) | 0.86 (−0.31 to 2.02) | 0.148 | 150/187 | 273/305 |
| Same nights: lit minus dark minutes before only | 2.96 (1.80 to 4.13) | 2.62 (1.88 to 3.37) | 0.34 (−1.05 to 1.72) | 0.634 | 150/187 | 273/305 |
| Same nights: lit minus dark minutes after only | 1.64 (0.66 to 2.62) | 0.19 (−0.54 to 0.92) | 1.45 (0.23 to 2.67) | 0.020 | 150/187 | 273/305 |
| Same nights: straight-line drift removed | 2.08 (1.12 to 3.04) | 1.22 (0.67 to 1.78) | 0.86 (−0.25 to 1.97) | 0.131 | 150/187 | 273/305 |
| Early lit minutes (≤10 min after the last dark minute) | 3.04 (2.35 to 3.73) | 1.82 (1.26 to 2.37) | 1.22 (0.34 to 2.10) | 0.007 | 208/269 | 455/543 |
| Sustained lit minutes (>10 min after the last dark minute) | 0.78 (0.24 to 1.32) | −0.53 (−0.93 to −0.13) | 1.31 (0.64 to 1.98) | <0.001 | 225/398 | 445/883 |
| **Mid-sleep minutes** | | | | | | |
| As reported: dark minutes within 30 min | 2.16 (1.48 to 2.84) | 0.65 (0.21 to 1.09) | 1.51 (0.70 to 2.32) | <0.001 | 204/319 | 442/639 |
| Dark minutes within 15 min | 1.41 (0.80 to 2.02) | 0.32 (−0.24 to 0.88) | 1.08 (0.26 to 1.91) | 0.010 | 164/234 | 337/367 |
| Dark minutes within 60 min | 2.67 (2.04 to 3.31) | 1.16 (0.75 to 1.56) | 1.52 (0.77 to 2.27) | <0.001 | 248/374 | 547/816 |
| Straight-line drift removed (30 min) | 1.89 (1.21 to 2.57) | 0.12 (−0.38 to 0.62) | 1.77 (0.93 to 2.61) | <0.001 | 204/319 | 442/639 |
| Nights with dark minutes before and after: lit minus all nearby dark minutes | 2.52 (1.47 to 3.56) | 1.81 (0.95 to 2.66) | 0.71 (−0.64 to 2.06) | 0.304 | 104/119 | 172/176 |
| Same nights: lit minus dark minutes before only | 2.77 (1.50 to 4.04) | 2.74 (1.70 to 3.78) | 0.03 (−1.61 to 1.67) | 0.972 | 104/119 | 172/176 |
| Same nights: lit minus dark minutes after only | 1.76 (0.67 to 2.85) | 0.46 (−0.45 to 1.38) | 1.29 (−0.13 to 2.72) | 0.075 | 104/119 | 172/176 |
| Same nights: straight-line drift removed | 2.13 (1.12 to 3.15) | 1.15 (0.41 to 1.89) | 0.98 (−0.27 to 2.24) | 0.124 | 104/119 | 172/176 |
| Early lit minutes (≤10 min after the last dark minute) | 2.91 (2.12 to 3.70) | 2.25 (1.57 to 2.93) | 0.66 (−0.38 to 1.71) | 0.212 | 154/204 | 320/359 |
| Sustained lit minutes (>10 min after the last dark minute) | 1.28 (0.58 to 1.98) | −0.04 (−0.54 to 0.46) | 1.32 (0.46 to 2.18) | 0.003 | 152/270 | 279/505 |
| **Mid-sleep minutes, still by tracker criteria** | | | | | | |
| As reported: dark minutes within 30 min | 2.00 (1.37 to 2.63) | 0.84 (0.41 to 1.27) | 1.16 (0.40 to 1.93) | 0.003 | 170/275 | 340/519 |
| Dark minutes within 15 min | 1.21 (0.61 to 1.82) | 0.56 (−0.01 to 1.14) | 0.65 (−0.18 to 1.48) | 0.124 | 128/178 | 248/273 |
| Dark minutes within 60 min | 2.44 (1.82 to 3.06) | 1.19 (0.81 to 1.56) | 1.25 (0.53 to 1.98) | 0.001 | 217/335 | 443/706 |
| Straight-line drift removed (30 min) | 1.63 (0.94 to 2.31) | 0.26 (−0.23 to 0.74) | 1.37 (0.53 to 2.20) | 0.001 | 170/275 | 340/519 |
| Nights with dark minutes before and after: lit minus all nearby dark minutes | 1.86 (1.00 to 2.73) | 1.71 (0.82 to 2.60) | 0.16 (−1.09 to 1.40) | 0.805 | 86/96 | 134/138 |
| Same nights: lit minus dark minutes before only | 2.07 (1.05 to 3.10) | 2.61 (1.52 to 3.69) | −0.53 (−2.02 to 0.96) | 0.483 | 86/96 | 134/138 |
| Same nights: lit minus dark minutes after only | 1.22 (0.30 to 2.13) | 0.51 (−0.49 to 1.52) | 0.70 (−0.66 to 2.06) | 0.312 | 86/96 | 134/138 |
| Same nights: straight-line drift removed | 1.46 (0.62 to 2.31) | 1.09 (0.31 to 1.86) | 0.38 (−0.77 to 1.52) | 0.520 | 86/96 | 134/138 |
| Early lit minutes (≤10 min after the last dark minute) | 2.40 (1.60 to 3.19) | 1.93 (1.27 to 2.59) | 0.47 (−0.56 to 1.50) | 0.371 | 126/179 | 251/303 |
| Sustained lit minutes (>10 min after the last dark minute) | 1.68 (0.95 to 2.42) | 0.27 (−0.21 to 0.75) | 1.41 (0.54 to 2.29) | 0.002 | 123/225 | 212/403 |

Heart rate (beats/min) in lit minutes of sleep minus that in nearby dark minutes, one difference per night, averaged over nights with standard errors clustered by participant (95% CI). The bedroom minus other-room difference compares the two sets of homes. Mid-sleep: at least 60 min from sleep onset and from the end of the sleep period. Still: no steps, scored asleep, and a valid stress value. The first row of each panel is the comparison in the Results. Each other row changes one element of it. Nights with dark minutes before and after the lit minutes are a subset, in which the lit minutes are compared with all nearby dark minutes, with the dark minutes before or after them only, and with a straight-line drift removed. Early and sustained lit minutes are those within and beyond 10 min after the last observed dark minute. They come from overlapping but different sets of nights, not the same events followed over time. Specified after the main results and exploratory.

#### Supplementary Table S7. All between-person cardiovascular tests

| **Outcome** | **Main model, per SD (95% CI)** | **q** | **n** | **With HbA1c, per SD (95% CI)** | **q** | **n** |
| --- | --- | --- | --- | --- | --- | --- |
| **Light during sleep (bedroom sensors), per SD** | | | | | | |
| Lowest sleeping heart rate, beats/min | 1.38 (0.49 to 2.27) | 0.022 | 539 | 1.28 (0.39 to 2.16) | 0.010 | 522 |
| Heart-rate spread during sleep, beats/min | 0.18 (0.06 to 0.30) | 0.023 | 539 | 0.18 (0.06 to 0.30) | 0.010 | 522 |
| Dipping, sleeping/daytime heart rate × 100 | 0.79 (0.21 to 1.36) | 0.038 | 539 | 0.87 (0.29 to 1.46) | 0.010 | 522 |
| Stress score during sleep, points | 2.67 (0.73 to 4.60) | 0.038 | 554 | 2.48 (0.56 to 4.40) | 0.021 | 537 |
| Breathing rate during sleep, breaths/min | 0.18 (−0.02 to 0.38) | 0.185 | 557 | 0.17 (−0.04 to 0.37) | 0.153 | 540 |
| Systolic blood pressure, mmHg | 0.32 (−0.97 to 1.61) | 0.709 | 580 |  |  |  |
| Diastolic blood pressure, mmHg | 0.07 (−0.81 to 0.95) | 0.904 | 580 |  |  |  |
| Clinic pulse, beats/min | 1.03 (0.05 to 2.01) | 0.130 | 580 |  |  |  |
| LDL cholesterol, mg/dL | −1.82 (−4.27 to 0.64) | 0.317 | 569 |  |  |  |
| HDL cholesterol, mg/dL | 0.35 (−0.93 to 1.63) | 0.709 | 570 |  |  |  |
| Triglycerides, log10 | −0.021 (−0.042 to 0.001) | 0.181 | 570 |  |  |  |
| NT-proBNP, log10 | 0.023 (−0.013 to 0.059) | 0.378 | 570 |  |  |  |
| Troponin T, log10 | 0.016 (−0.009 to 0.041) | 0.378 | 570 |  |  |  |
| **Lights-off (later), per SD** | | | | | | |
| Lowest sleeping heart rate, beats/min | 1.06 (0.56 to 1.55) | <0.001 | 1357 | 1.03 (0.52 to 1.53) | <0.001 | 1319 |
| Heart-rate spread during sleep, beats/min | 0.17 (0.09 to 0.24) | <0.001 | 1357 | 0.16 (0.08 to 0.24) | <0.001 | 1319 |
| Dipping, sleeping/daytime heart rate × 100 | 0.57 (0.20 to 0.94) | 0.022 | 1356 | 0.64 (0.26 to 1.02) | 0.004 | 1318 |
| Stress score during sleep, points | 1.87 (0.65 to 3.09) | 0.022 | 1394 | 1.90 (0.68 to 3.12) | 0.009 | 1356 |
| Breathing rate during sleep, breaths/min | 0.02 (−0.09 to 0.12) | 0.826 | 1394 | 0.00 (−0.11 to 0.10) | 0.982 | 1356 |
| Systolic blood pressure, mmHg | 0.20 (−0.55 to 0.95) | 0.709 | 1652 |  |  |  |
| Diastolic blood pressure, mmHg | −0.23 (−0.66 to 0.21) | 0.496 | 1652 |  |  |  |
| Clinic pulse, beats/min | 0.64 (0.07 to 1.21) | 0.100 | 1652 |  |  |  |
| LDL cholesterol, mg/dL | −0.43 (−2.09 to 1.23) | 0.709 | 1624 |  |  |  |
| HDL cholesterol, mg/dL | −0.69 (−1.42 to 0.04) | 0.181 | 1626 |  |  |  |
| Triglycerides, log10 | 0.003 (−0.008 to 0.014) | 0.709 | 1626 |  |  |  |
| NT-proBNP, log10 | −0.007 (−0.026 to 0.012) | 0.646 | 1626 |  |  |  |
| Troponin T, log10 | 0.012 (0.002 to 0.023) | 0.097 | 1626 |  |  |  |
| **Lit minutes after dusk, per SD** | | | | | | |
| Lowest sleeping heart rate, beats/min | 0.52 (0.06 to 0.98) | 0.100 | 1423 | 0.53 (0.07 to 1.00) | 0.039 | 1385 |
| Heart-rate spread during sleep, beats/min | 0.04 (−0.03 to 0.11) | 0.490 | 1423 | 0.05 (−0.02 to 0.13) | 0.193 | 1385 |
| Dipping, sleeping/daytime heart rate × 100 | 0.35 (−0.03 to 0.73) | 0.185 | 1422 | 0.34 (−0.04 to 0.73) | 0.122 | 1384 |
| Stress score during sleep, points | 0.46 (−0.69 to 1.61) | 0.646 | 1463 | 0.60 (−0.55 to 1.75) | 0.351 | 1425 |
| Breathing rate during sleep, breaths/min | 0.01 (−0.09 to 0.11) | 0.885 | 1463 | 0.01 (−0.09 to 0.11) | 0.851 | 1425 |
| Systolic blood pressure, mmHg | −0.54 (−1.32 to 0.25) | 0.369 | 1737 |  |  |  |
| Diastolic blood pressure, mmHg | −0.18 (−0.66 to 0.29) | 0.646 | 1737 |  |  |  |
| Clinic pulse, beats/min | 0.37 (−0.19 to 0.92) | 0.378 | 1737 |  |  |  |
| LDL cholesterol, mg/dL | 0.55 (−1.21 to 2.31) | 0.709 | 1708 |  |  |  |
| HDL cholesterol, mg/dL | −0.18 (−0.94 to 0.58) | 0.709 | 1710 |  |  |  |
| Triglycerides, log10 | −0.004 (−0.016 to 0.007) | 0.646 | 1710 |  |  |  |
| NT-proBNP, log10 | 0.001 (−0.017 to 0.018) | 0.959 | 1710 |  |  |  |
| Troponin T, log10 | 0.008 (−0.002 to 0.019) | 0.265 | 1710 |  |  |  |

Per SD of each habitual exposure across the homes in each analysis (light during sleep: bedroom-sensor homes), from the between-person model adjusted for age, site, season, diabetes group, and BMI and, for the night-time markers, also for HbA1c. q: Benjamini–Hochberg false-discovery-rate-adjusted p values within each model (39 tests in the main model, 15 with HbA1c). Because each family was corrected separately, q values are not comparable between the two models. Dipping: sleeping divided by daytime heart rate × 100 (higher values mean less dipping). Triglycerides, NT-proBNP, and troponin T were log10-transformed. HDL, high-density lipoprotein; LDL, low-density lipoprotein; NT-proBNP, N-terminal pro-B-type natriuretic peptide.

#### Supplementary Table S8. Inter-individual glycemic models

| **Exposure** | **Outcome** | **Estimate, SD per SD** | **Standard error** | **p** | **Bonferroni p** | **n** |
| --- | --- | --- | --- | --- | --- | --- |
| Lit minutes after dusk (more) | HbA1c | −0.007 | 0.020 | 0.743 | 1.000 | 1695 |
| Lit minutes after dusk (more) | Visit glucose | 0.015 | 0.022 | 0.489 | 1.000 | 1711 |
| Lit minutes after dusk (more) | C-peptide | 0.000 | 0.023 | 0.991 | 1.000 | 1707 |
| Usual lights-off (later) | HbA1c | 0.067 | 0.021 | 0.001 | 0.015 | 1611 |
| Usual lights-off (later) | Visit glucose | 0.069 | 0.022 | 0.002 | 0.027 | 1627 |
| Usual lights-off (later) | C-peptide | −0.008 | 0.026 | 0.757 | 1.000 | 1623 |
| Usual sleep duration (longer) | HbA1c | −0.079 | 0.023 | <0.001 | 0.008 | 1471 |
| Usual sleep duration (longer) | Visit glucose | −0.038 | 0.024 | 0.118 | 1.000 | 1485 |
| Usual sleep duration (longer) | C-peptide | −0.003 | 0.026 | 0.913 | 1.000 | 1481 |
| Usual sleep midpoint (later) | HbA1c | −0.043 | 0.030 | 0.157 | 1.000 | 1471 |
| Usual sleep midpoint (later) | Visit glucose | 0.001 | 0.029 | 0.967 | 1.000 | 1485 |
| Usual sleep midpoint (later) | C-peptide | 0.017 | 0.025 | 0.487 | 1.000 | 1481 |
| Night-to-night variability in sleep timing (more) | HbA1c | −0.056 | 0.030 | 0.061 | 0.917 | 1471 |
| Night-to-night variability in sleep timing (more) | Visit glucose | −0.041 | 0.013 | 0.002 | 0.032 | 1485 |
| Night-to-night variability in sleep timing (more) | C-peptide | 0.003 | 0.070 | 0.965 | 1.000 | 1481 |

Each glycemic measure regressed on one person-level exposure, adjusted for age, BMI, diabetes group, site, and season. Outcome and exposure were standardized, so estimates are SDs of the outcome per SD of the exposure. Bonferroni p = p × 15, capped at 1. Four models had Bonferroni p<0.05.

#### Supplementary Table S9. Habitual light during sleep and heart-rate markers: additional adjustment

| **Adjustment** | **Main model, per SD (95% CI)** | **n** | **With HbA1c, per SD (95% CI)** | **n** |
| --- | --- | --- | --- | --- |
| **Lowest sleeping heart rate, beats/min: added covariates** | | | | |
| As reported, all participants | 1.38 (0.49 to 2.27) | 539 | 1.28 (0.39 to 2.16) | 522 |
| As reported, participants with all three covariates | 1.84 (0.85 to 2.84) | 395 | 1.72 (0.74 to 2.70) | 384 |
| + daily steps (log10) | 1.57 (0.68 to 2.46) | 395 | 1.50 (0.62 to 2.39) | 384 |
| + share of sleep with oxygen saturation <90% | 1.91 (0.90 to 2.92) | 395 | 1.79 (0.81 to 2.78) | 384 |
| + depression score (CES-D-10) | 1.85 (0.85 to 2.86) | 395 | 1.73 (0.74 to 2.72) | 384 |
| + all three | 1.64 (0.72 to 2.56) | 395 | 1.58 (0.67 to 2.49) | 384 |
| **Dipping, sleeping/daytime heart rate × 100: added covariates** | | | | |
| As reported, all participants | 0.79 (0.21 to 1.36) | 539 | 0.87 (0.29 to 1.46) | 522 |
| As reported, participants with all three covariates | 0.92 (0.25 to 1.59) | 395 | 1.00 (0.32 to 1.68) | 384 |
| + daily steps (log10) | 1.03 (0.37 to 1.68) | 395 | 1.09 (0.42 to 1.75) | 384 |
| + share of sleep with oxygen saturation <90% | 0.94 (0.27 to 1.61) | 395 | 1.03 (0.35 to 1.71) | 384 |
| + depression score (CES-D-10) | 0.91 (0.24 to 1.58) | 395 | 0.99 (0.31 to 1.67) | 384 |
| + all three | 1.05 (0.39 to 1.70) | 395 | 1.12 (0.45 to 1.78) | 384 |
| **Stress score during sleep, points: added covariates** | | | | |
| As reported, all participants | 2.67 (0.73 to 4.60) | 554 | 2.48 (0.56 to 4.40) | 537 |
| As reported, participants with all three covariates | 3.15 (0.88 to 5.41) | 409 | 2.90 (0.69 to 5.11) | 398 |
| + daily steps (log10) | 2.53 (0.48 to 4.59) | 409 | 2.43 (0.41 to 4.45) | 398 |
| + share of sleep with oxygen saturation <90% | 3.23 (0.95 to 5.52) | 409 | 3.00 (0.78 to 5.22) | 398 |
| + depression score (CES-D-10) | 3.23 (0.93 to 5.53) | 409 | 2.97 (0.72 to 5.21) | 398 |
| + all three | 2.67 (0.54 to 4.79) | 409 | 2.57 (0.48 to 4.65) | 398 |
| **Stress score during sleep, points: adjusted for the lowest sleeping heart rate** | | | | |
| As reported, all participants | 2.67 (0.73 to 4.60) | 554 | 2.48 (0.56 to 4.40) | 537 |
| As reported, participants with both measures | 2.89 (0.91 to 4.87) | 537 | 2.72 (0.75 to 4.68) | 520 |
| + lowest sleeping heart rate | 0.00 (−1.12 to 1.13) | 537 | 0.09 (−1.06 to 1.24) | 520 |

Bedroom-sensor homes. Estimates are per SD of habitual light during sleep, from the between-person model adjusted for age, BMI, site, season, and diabetes group, and in the second model also HbA1c, with heteroskedasticity-robust (HC3) standard errors. Each “participants with” row refits the reported model in the participants with the added measures, so the rows below it differ only by the added variable. Dipping: sleeping divided by daytime heart rate × 100 (higher values mean less dipping). CES-D-10, 10-item Center for Epidemiologic Studies Depression Scale.

#### Supplementary Table S10. Heart-rate differences by diabetes group: adjustment for BMI and other covariates

| **Adjustment** | **Oral or non-insulin medication (95% CI)** | **% attenuation** | **Insulin (95% CI)** | **% attenuation** | **n** |
| --- | --- | --- | --- | --- | --- |
| **Lowest sleeping heart rate, beats/min** | | | | | |
| Table 2 model, all participants | 5.33 (4.20 to 6.46) |  | 7.69 (5.94 to 9.43) |  | 1426 |
| Table 2 model, participants with all covariates | 5.38 (4.11 to 6.64) |  | 8.07 (6.17 to 9.97) |  | 1136 |
| + BMI | 4.51 (3.22 to 5.79) | 16 | 6.76 (4.82 to 8.71) | 16 | 1136 |
| + BMI, daily steps, oxygen desaturation, and depression score | 4.54 (3.40 to 5.68) | 16 | 6.62 (4.90 to 8.34) | 18 | 1136 |
| **Dipping, sleeping/daytime heart rate × 100** | | | | | |
| Table 2 model, all participants | 3.18 (2.21 to 4.15) |  | 5.45 (4.15 to 6.75) |  | 1425 |
| Table 2 model, participants with all covariates | 3.13 (2.05 to 4.22) |  | 5.46 (4.09 to 6.83) |  | 1135 |
| + BMI | 2.29 (1.23 to 3.34) | 27 | 4.19 (2.81 to 5.58) | 23 | 1135 |
| + BMI, daily steps, oxygen desaturation, and depression score | 2.38 (1.33 to 3.43) | 24 | 4.30 (2.94 to 5.67) | 21 | 1135 |
| **Stress score during sleep, points** | | | | | |
| Table 2 model, all participants | 11.45 (8.65 to 14.24) |  | 15.32 (11.19 to 19.44) |  | 1467 |
| Table 2 model, participants with all covariates | 11.15 (8.08 to 14.23) |  | 15.30 (10.80 to 19.81) |  | 1171 |
| + BMI | 9.18 (6.10 to 12.25) | 18 | 12.29 (7.69 to 16.89) | 20 | 1171 |
| + BMI, daily steps, oxygen desaturation, and depression score | 9.42 (6.57 to 12.26) | 16 | 12.12 (7.88 to 16.36) | 21 | 1171 |

Differences from participants without diabetes in the model of Table 2 (age per 10 years, site, season, and sensor room, with heteroskedasticity-robust standard errors), then refitted in the participants with BMI, daily steps, oxygen desaturation during sleep, and depression score. % attenuation: reduction in the difference, in the same participants, after adding the variables. Dipping: sleeping divided by daytime heart rate × 100 (higher values mean less dipping).

#### Supplementary Table S11. Site and the within-night heart-rate difference between bedroom and other-room sensors

| **Model or site** | **Bedroom sensor** | **Other room** | **Bedroom minus other room** | **p** | **Adults (bedroom / other)** | **Nights (both rooms)** |
| --- | --- | --- | --- | --- | --- | --- |
| **All minutes asleep without steps** | | | | | | |
| As reported (sensor room only) | 1.70 (1.14 to 2.27) | 0.06 (−0.30 to 0.43) | 1.64 (0.97 to 2.31) | <0.001 | 289/448 | 1733 |
| Adjusted for site | – | – | 1.63 (0.98 to 2.27) | <0.001 | 289/448 | 1733 |
| Adjusted for site, season, diabetes group, and age | – | – | 1.52 (0.89 to 2.16) | <0.001 | 289/448 | 1733 |
| Within site: Birmingham | 1.32 (0.63 to 2.01) | −0.08 (−0.78 to 0.62) | 1.40 (0.41 to 2.38) | 0.005 | 106/158 | 634 |
| Within site: San Diego | 2.06 (0.77 to 3.34) | 0.11 (−0.61 to 0.82) | 1.95 (0.49 to 3.42) | 0.009 | 92/88 | 439 |
| Within site: Seattle | 1.78 (0.94 to 2.62) | 0.16 (−0.35 to 0.66) | 1.62 (0.65 to 2.60) | 0.001 | 91/202 | 660 |
| Room × site interaction |  |  |  | 0.824 |  |  |
| **Mid-sleep minutes** | | | | | | |
| As reported (sensor room only) | 2.16 (1.48 to 2.84) | 0.65 (0.21 to 1.09) | 1.51 (0.70 to 2.32) | <0.001 | 204/319 | 1081 |
| Adjusted for site | – | – | 1.45 (0.65 to 2.24) | <0.001 | 204/319 | 1081 |
| Adjusted for site, season, diabetes group, and age | – | – | 1.33 (0.54 to 2.12) | 0.001 | 204/319 | 1081 |
| Within site: Birmingham | 1.65 (0.81 to 2.50) | 0.49 (−0.30 to 1.28) | 1.16 (0.01 to 2.32) | 0.048 | 73/121 | 417 |
| Within site: San Diego | 2.48 (1.10 to 3.87) | 1.06 (0.13 to 1.99) | 1.43 (−0.24 to 3.09) | 0.093 | 64/55 | 265 |
| Within site: Seattle | 2.42 (1.15 to 3.69) | 0.63 (0.00 to 1.26) | 1.79 (0.37 to 3.20) | 0.013 | 67/143 | 399 |
| Room × site interaction |  |  |  | 0.799 |  |  |
| **Mid-sleep minutes, still by tracker criteria** | | | | | | |
| As reported (sensor room only) | 2.00 (1.37 to 2.63) | 0.84 (0.41 to 1.27) | 1.16 (0.40 to 1.93) | 0.003 | 170/275 | 859 |
| Adjusted for site | – | – | 1.14 (0.36 to 1.91) | 0.004 | 170/275 | 859 |
| Adjusted for site, season, diabetes group, and age | – | – | 1.09 (0.32 to 1.86) | 0.006 | 170/275 | 859 |
| Within site: Birmingham | 1.55 (0.79 to 2.31) | 0.79 (0.07 to 1.50) | 0.77 (−0.28 to 1.81) | 0.151 | 58/109 | 332 |
| Within site: San Diego | 2.15 (0.99 to 3.32) | 1.18 (0.10 to 2.26) | 0.98 (−0.61 to 2.56) | 0.227 | 56/48 | 206 |
| Within site: Seattle | 2.42 (1.06 to 3.78) | 0.74 (0.13 to 1.35) | 1.68 (0.19 to 3.16) | 0.027 | 56/118 | 321 |
| Room × site interaction |  |  |  | 0.614 |  |  |

Heart rate (beats/min) in lit minutes of sleep minus that in nearby dark minutes (within 30 min), one difference per night (95% CI). The bedroom minus other-room difference is from linear regression of the nightly differences on sensor room, with standard errors clustered by participant. The adjusted rows add site, and then site, season, diabetes group, and age, to that model and estimate only the difference (–). The within-site rows fit the unadjusted model in each site’s participants, and their bedroom and other-room values are averages over that site’s nights. The interaction p value is a joint Wald test of the room × site terms. The “As reported” rows match the first row of each panel of Table S6. Mid-sleep and still minutes are defined as in Table S6. Specified after the main results.

#### Supplementary Fig. S1

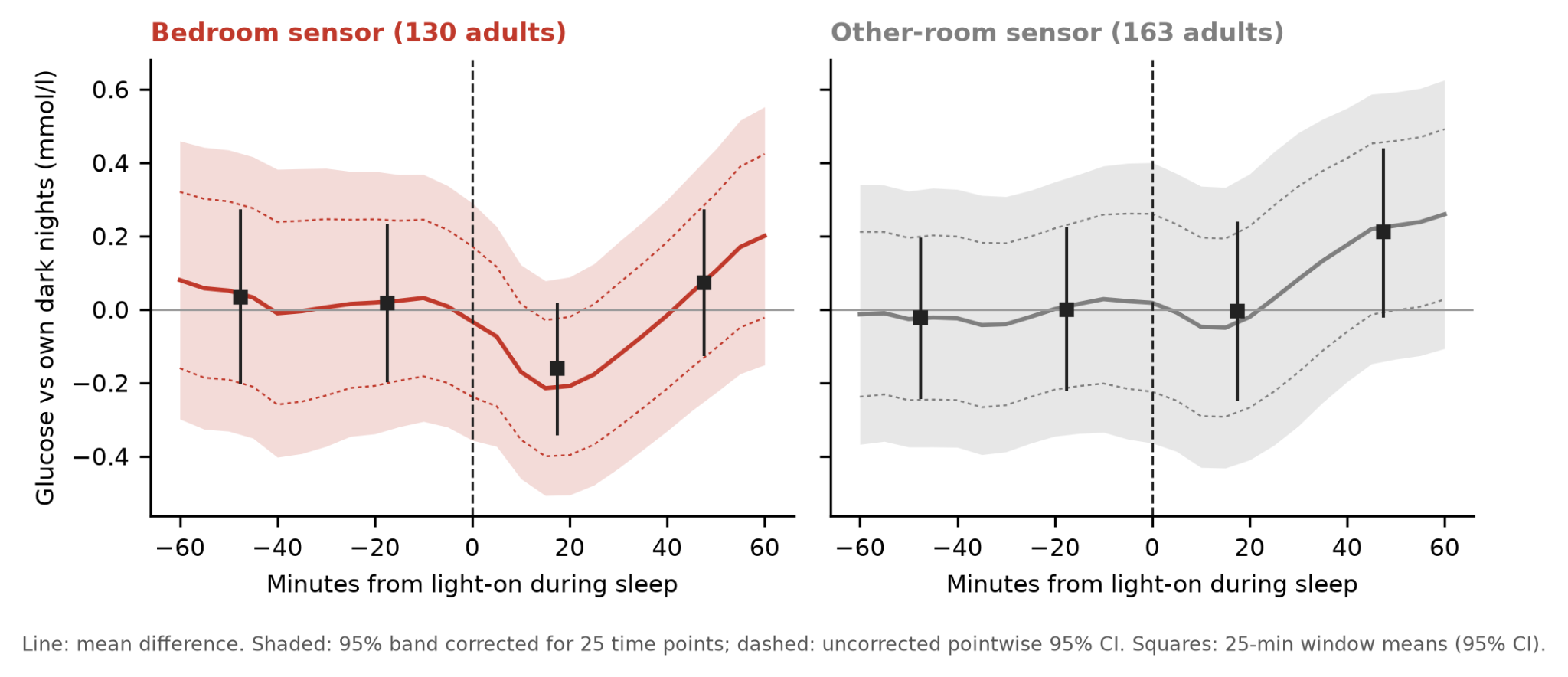

**Supplementary Fig. S1.** Glucose around light-on during sleep. Mean difference in glucose (mmol/l) between nights with a light-on event and the same person’s nights with no light in the first 5 h of sleep, compared at the same time since sleep onset, averaged within each person and then across people. A light-on event was the first light lasting ≥2 min, occurring at least 60 min after sleep onset and within the first 5 h of sleep. Left: bedroom sensors (130 adults). Right: other-room sensors (163 adults). Shaded: 95% confidence bands corrected for 25 time points (Bonferroni). Dashed lines: uncorrected pointwise 95% CIs. Squares: means over four 25-min periods (95% CI).

#### Supplementary Fig. S2

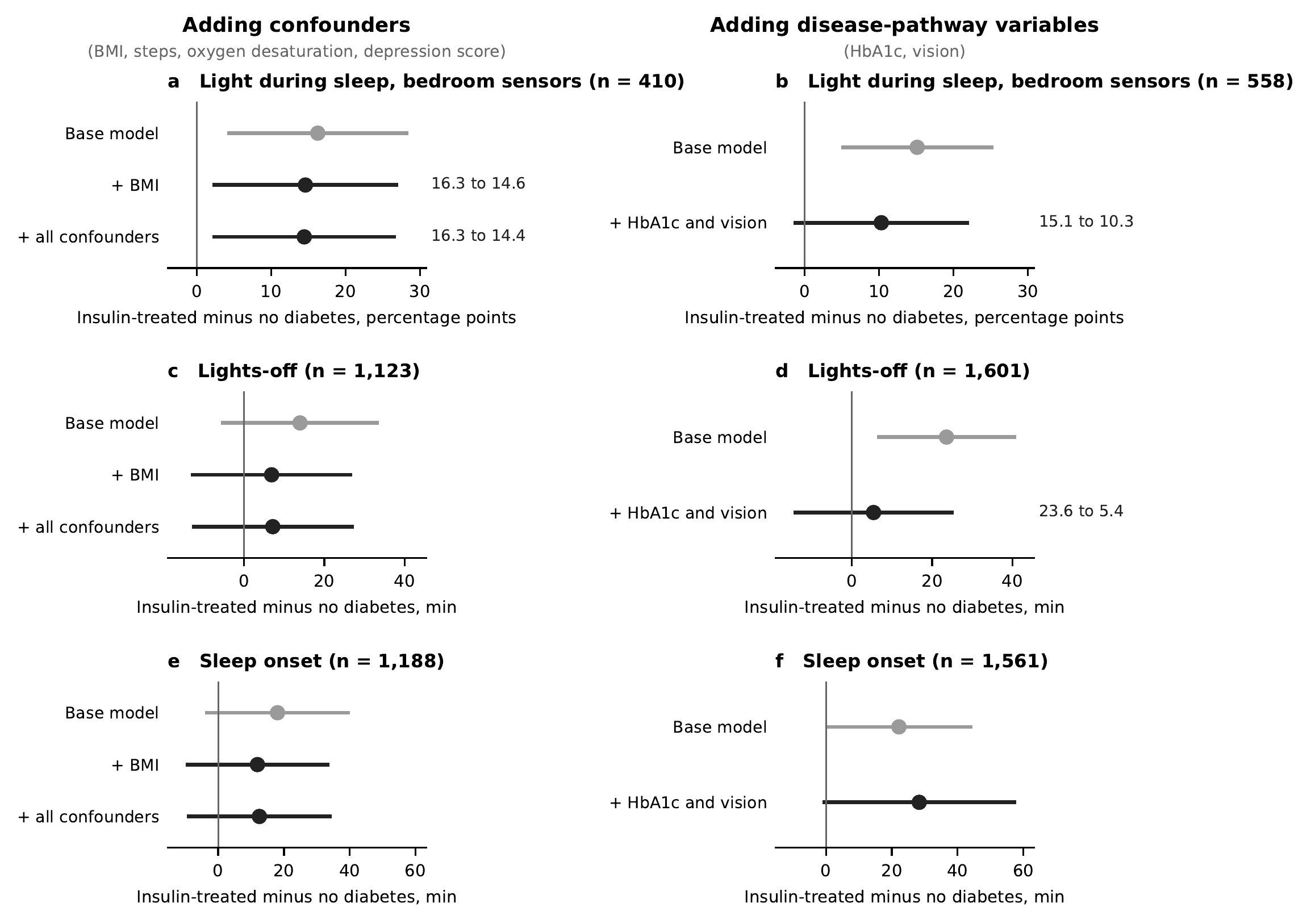

**Supplementary Fig. S2.** Differences between adults treated with insulin and adults without diabetes in light during sleep (measured by bedroom sensors), lights-off, and sleep onset, after adding confounders or after adding disease-pathway variables. Left column (a, c, e) shows the base model, then after adding BMI, then after adding all confounders. Right column (b, d, f) shows the base model, then after adding HbA1c and vision. First row (a, b) shows the difference in light during sleep, in percentage points, for confounders and pathways, respectively. Second row (c, d) shows lights-off, in min. Third row (e, f) shows sleep onset, in min. Circles are point estimates and horizontal lines 95% confidence intervals. Grey: base model. Black: adjusted models. Numbers at right: the estimate before and after adding the variables, shown only when the base difference’s 95% CI excluded zero (hence none in c, e, and f. In f, adding HbA1c and vision increased the sleep-onset difference). Each column uses only adults with complete data for that set of variables, so base estimates differ between columns. n: number of adults in each analysis.

### STROBE checklist

Items of the STROBE statement for cross-sectional studies, with where each is reported in the manuscript and in this Supplementary Information.

| **Topic** | **Item** | **Recommendation** | **Reported in** |
| --- | --- | --- | --- |
| Title and abstract | 1a | Study design named with a common term in the title or abstract | Title (within-person and negative-control analyses); Abstract |
| Title and abstract | 1b | Informative, balanced summary of what was done and found | Abstract |
| Background | 2 | Scientific background and rationale | Introduction, paragraphs 1 to 4 |
| Objectives | 3 | Specific objectives and hypotheses | Introduction, last paragraph (three aims; hypothesis; glucose primary, heart rate exploratory secondary) |
| Study design | 4 | Key elements of the design, early in the paper | Methods, Study population; Methods, Statistical analysis (between- and within-participant comparisons; other-room sensors as a negative control) |
| Setting | 5 | Setting, locations, and relevant dates | Methods, Study population (three US sites; AI-READI version 3.0.0; recruitment and visit procedures in the AI-READI protocol paper); site and season adjusted for in the between-person models and in a sensitivity analysis of the within-night room contrast (Supplementary Table S11), and constant within person in the within-person models |
| Participants | 6a | Eligibility, sources, and methods of selection | Methods, Study population (adults aged 40 years or older in four recruitment groups); Methods, Evening light (at least five eligible evenings) |
| Variables | 7 | Outcomes, exposures, confounders, and effect modifiers defined | Methods: Home light sensing, Evening light, Sleep and light during sleep, Glucose and clinical measures, Exploratory secondary analyses; Supplementary methods |
| Data sources and measurement | 8 | Sources and methods of measurement; comparability across groups | Methods (light sensor, wrist tracker, blinded continuous glucose monitor); Supplementary Information (sensor processing, coverage rules, data checks, minute-level rules; Table S1, sensor-room keywords) |
| Bias | 9 | Efforts to address potential sources of bias | Methods, Statistical analysis (within-participant comparisons; other-room negative control; adjustment for awake minutes; movement groups around light-on; timing checks; site adjustment of the room contrast); Supplementary Tables S4 (homes by sensor room), S6 (timing checks), and S11 (site); Discussion, Strengths and limitations (including the site imbalance between bedroom and other-room homes) |
| Study size | 10 | How the study size was arrived at | Methods, Study population (every eligible participant analyzed; no sample-size calculation); Results, Participants; Supplementary Table S3 |
| Quantitative variables | 11 | How quantitative variables were handled | Methods (per 10 percentage points of the sleep period lit; per 1 h of lights-off; per SD for habitual exposures; log10 brightness); Tables 1 and 2, legends |
| Statistical methods | 12a | All statistical methods, including control of confounding | Methods, Statistical analysis; Supplementary methods, Tables S7 and S8 (every between-person cardiovascular test and glycemic model, with corrected p values), and Tables S9 and S10 (further confounder adjustment) |
| Statistical methods | 12b | Subgroups and interactions | Methods, Statistical analysis (room by treatment and room by site interactions); Supplementary Information (exposure by room and room by treatment interactions) |
| Statistical methods | 12c | Missing data | Methods, Statistical analysis (complete data for each model); Methods, Home light sensing (at least 80% of expected readings; missing time not counted as dark) |
| Statistical methods | 12d | Sampling strategy | Recruitment was stratified by diabetes group. Group is the exposure in Table 2 and a covariate in the glycemic and habitual heart-rate models, and within-person comparisons hold it constant (Methods, Statistical analysis); no weighting |
| Statistical methods | 12e | Sensitivity analyses | Methods, Statistical analysis (sleep periods of at least 5 h; same nights; same-evening glucose; timing checks of the within-night heart-rate difference; site adjustment of the room contrast); Supplementary Tables S6, S9, S10, and S11 |
| Participants | 13a | Numbers at each stage of the study | Results, Participants; Supplementary Table S3 |
| Participants | 13b | Reasons for non-participation at each stage | Results, Participants (homes without five eligible evenings were excluded); Supplementary Table S3 |
| Participants | 13c | Flow diagram | Supplementary Table S3 (participants, nights, and events in each analysis) |
| Descriptive data | 14a | Characteristics of participants, exposures, and potential confounders | Table 1; Table 2; Results, Light, sleep, and the sleeping heart across diabetes groups; Supplementary Tables S4 (by sensor room) and S5 (light during sleep by group) |
| Descriptive data | 14b | Number of participants with missing data for each variable | Table 1, legend (BMI and HbA1c); Table 2 (n for each row); Supplementary Table S3 |
| Outcome data | 15 | Numbers of outcome events or summary measures | Results; Figs. 2 and 3; Table 2; Supplementary Information (nocturnal glucose lows; glucose around light-on) |
| Main results | 16a | Adjusted estimates with precision; which confounders and why | Results (all estimates with 95% confidence intervals); Methods, Statistical analysis (covariates; person fixed effects within participants); Supplementary Tables S7 to S10 (all between-person estimates; added confounders) |
| Main results | 16b | Category boundaries for categorized continuous variables | Results, Light, sleep, and the sleeping heart across diabetes groups (at least 10% and at least 50% of the sleep period lit); Fig. 3 (movement groups); Supplementary Table S5 |
| Main results | 16c | Relative risk translated into absolute risk | Not applicable: no risk outcomes |
| Other analyses | 17 | Subgroups, interactions, and sensitivity analyses | Results (by diabetes treatment; mid-sleep and still minutes; movement groups; adjustment for awake minutes, daily steps, oxygen desaturation, and depression score; timing checks); Discussion, Strengths and limitations (site adjustment); Supplementary Tables S6 to S11 |
| Key results | 18 | Key results summarized with reference to the objectives | Discussion, first paragraph |
| Limitations | 19 | Limitations, sources of bias or imprecision, direction and magnitude | Discussion, Light at night and the sleeping heart (waking and arousal); Discussion, Strengths and limitations |
| Interpretation | 20 | Cautious overall interpretation | Discussion; Conclusions |
| Generalizability | 21 | External validity | Discussion, Strengths and limitations (one participant-placed sensor per home, not at the eye; AI-READI recruitment groups) |
| Funding | 22 | Funding sources and role of the funders | Funding |

Source: von Elm E, et al. The Strengthening the Reporting of Observational Studies in Epidemiology (STROBE) statement: guidelines for reporting observational studies. J Clin Epidemiol. 2008;61(4):344–349.
